# CardioWeave: Multimodal Longitudinal Learning from Electrocardiograms and Echocardiograms for Cardiovascular Phenotyping

**DOI:** 10.64898/2026.12.07.26369841

**Authors:** Sam F. Friedman, Arash A. Nargesi, Valentina D’Souza, Tal Shnitzer, Carl Andrews, Aarno Palotie, Shaan Khurshid, Jen Ho, Mahnaz Maddah, Patrick T. Ellinor

## Abstract

Clinical cardiovascular assessment combines diagnostic modalities and prior studies, but most artificial intelligence models in this domain are currently limited to single tests obtained at a single encounter. We developed a multimodal longitudinal framework that detects cardiovascular disorders and phenotypes from joint temporal representations of electrocardiograms and echocardiograms. The study included 1,939,742 electrocardiograms and 7,908,405 echocardiogram videos in total, drawn from 45,572 individuals at Massachusetts General Hospital, 32,224 at Brigham and Women’s Hospital and 11,365 from FinnGen. Across a broad range of cardiometabolic phenotypes, our multimodal and longitudinal model, CardioWeave, outperforms single-modality and snapshot algorithms in most comparisons. Our approach elucidates the heterogeneous contribution of longitudinal vs. multimodal data to the phenotyping of cardiometabolic conditions, and enables modular integration of external foundation models without need for end-to-end retraining.

## Introduction

Treatment of cardiovascular disease requires integrating information across a wide spectrum of data modalities, differential diagnoses, and patient trajectories. Clinical reasoning in cardiovascular medicine is inherently: 1) multimodal, as clinicians combine information across various modalities, such as electrocardiography (ECG) and medical imaging, 2) temporal, as clinicians often account for longitudinal trends in physiological metrics and measurements, such as changes in left ventricular ejection fraction (LVEF) over time, and 3) holistic, as clinicians consider varying differential diagnoses and comorbidities, such as new development of heart failure in patients with prior myocardial infarction or underlying valvular disease.

Deep learning has successfully been used to capture digital signatures of a variety of cardiovascular conditions, such as hypertension^1^, coronary artery disease^2^, arrhythmia^3^, and structural heart disease^4^ within high-dimensional data, including ECGs and echocardiograms^5,6^. However, the vast majority of clinical deep learning algorithms were designed to model one or a limited set of phenotypes using data from a single diagnostic modality obtained at a single point in time. To overcome the limitations of unimodal and snapshot algorithms, new learning paradigms are necessary to capture the real-world breadth and temporal dynamics of clinical data.

First, multimodal algorithms are needed to make joint inferences across multiple data streams. Previous attempts to combine unimodal predictions from ECGs, echocardiograms, and angiograms have been shown to enhance the discrimination of disease phenotypes, such as cardiac biological aging^7,8^ and transthyretin amyloid cardiomyopathy^9^. Nevertheless, such methods have shown limited capabilities to capture high-dimensional interactions across modalities. Second, longitudinal modeling of electronic health records (EHRs) has been shown to improve cardiovascular risk prediction^10,11^. Learning the contextual representations of cardiovascular conditions within longitudinal data improves the prediction of disease trajectories^12^, progression^13^, and adverse clinical outcomes^11,14^, although previous works have been mostly limited to text and tabular diagnoses. Third, AI models are rapidly progressing with new models consistently improving benchmark performance. Modular algorithms, which can be updated in a piecemeal fashion, are needed to keep pace with this rapid progress.

In this study, we propose CardioWeave, a modular framework for multimodal and longitudinal assessment of cardiovascular disease from ECGs and echocardiograms. This method takes advantage of previously-trained unimodal foundational encoders which generate separate representations for each modality^15,16^. Our approach then integrates the sequence of ECG and echocardiogram encodings with a transformer^17^ operating on the latent representations as a continuous token space. This design decouples representation learning from multimodal and temporal integration, enabling efficient combination of encoders trained on large, diverse, and geographically-distributed datasets. We demonstrate that our framework improves diagnostic performance across a broad set of cardiometabolic phenotypes. It also supports inference when only a subset of modalities are available, with diagnostic performance gains preserved even when inference is performed on a single modality following cross-modal training. We then quantify the specific contributions of multimodal and longitudinal integrations and demonstrate that incremental yields are disease-specific. Finally, we demonstrate the feasibility of integrating external foundation models in our framework with no need for end-to-end retraining, bypassing computationally expensive raw-input pretraining of the unimodal backbones and instead performing lightweight downstream alignment and temporal transformer training directly in the latent embedding space. This feature offers the possibility of incorporating rapidly evolving modality-specific foundation models in a unified framework to compound their diagnostic gains. In summary, our results establish a generalizable approach for integrating heterogeneous clinical data across modalities and over time.

## Results

### Dataset and Model Development

Training data were assembled from a cohort of individuals who underwent ECG and echocardiography as part of their ambulatory cardiovascular or primary care at Massachusetts General Hospital (MGH), a tertiary medical center in Boston, USA^4,18^. This dataset comprised 1,094,656 ECGs and 4,391,610 echocardiogram videos derived from 129,424 echocardiography studies across 45,572 unique individuals. Each ECG was linked to the temporally nearest echocardiography study within a three-year window. An overview of this dataset is shown in **Figure 1** and the detailed CONSORT diagram in **Supplement Figure 1**.

**Figure 1:**
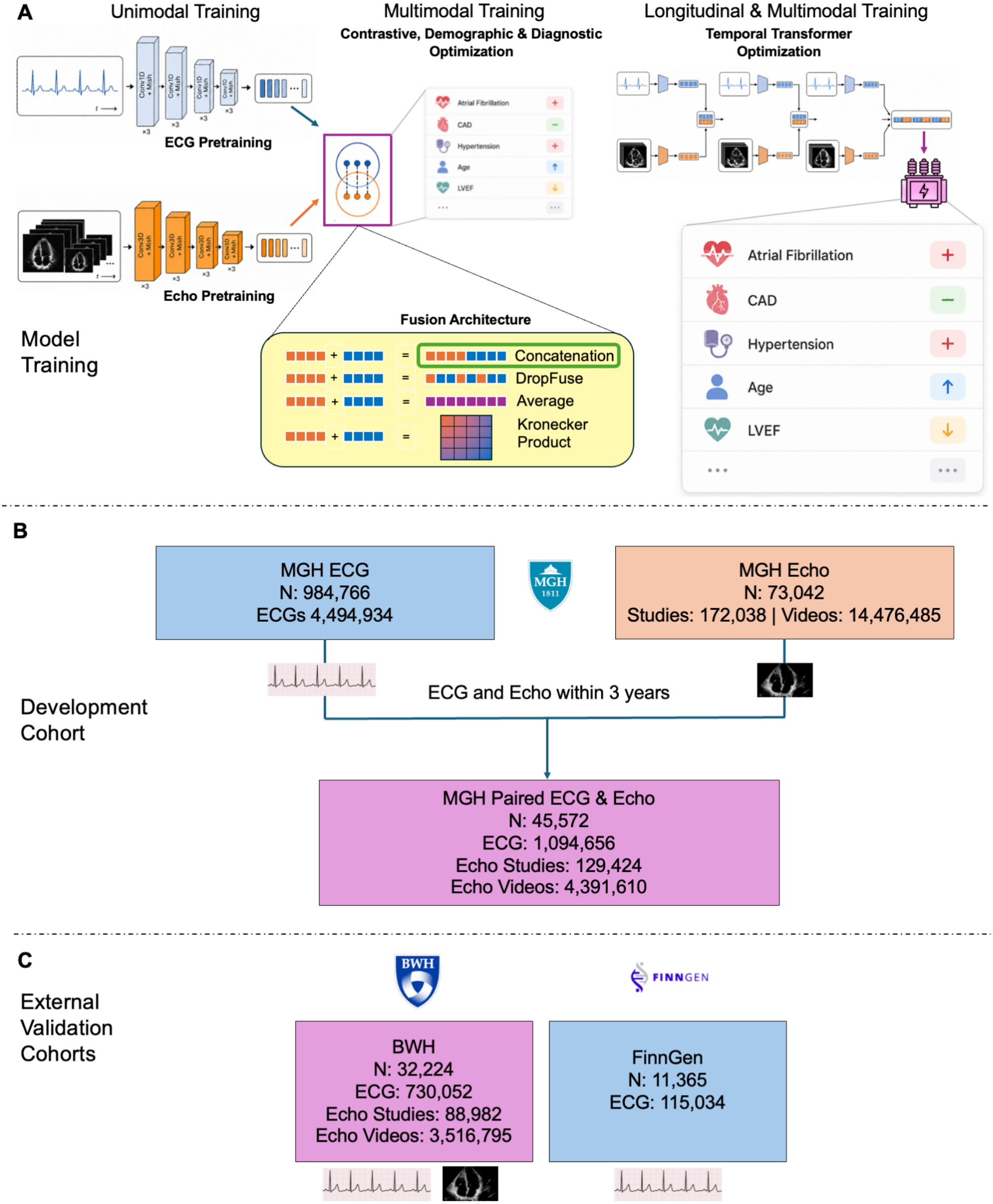
Overview. Schematic of model architecture (A), development cohort (B), and external validation (C). Modality-specific ECG and echo encoders are pretrained separately, fused using multimodal contrastive and supervised learning, and extended with a longitudinal transformer that reasons over serial paired studies for diagnosis of 20 cardiovascular and metabolic phenotypes. The lower panels summarize cohort construction at MGH, ECG-echo pairing within a three-year window, and external validation at BWH and FinnGen.

Medical records of 45,572 individuals were available within the study timeframe and were used for supervised fine-tuning (**Table 1**). The model was validated at Brigham and Women’s Hospital (BWH), another tertiary medical center in Boston, USA, and in FinnGen, a dataset of over 500,348 people representing around 10% of the total Finland population, of whom 11,365 had at least one ECG from the EA3 Pilot Study and were included in our analysis^19^. The mean age of the study population at MGH was 54 ± 15 years and 50.4% were male. Clinical characteristics of individuals in three cohorts are presented in **Table 1**, and the train, validation, and test sets in **Supplement Table 1**. The same partition is re-used for all training phases so none of the internal test examples from MGH are used in any model derivation.

**Table 1:** Cohort characteristics Baseline demographic and clinical characteristics for the internal MGH cohort and external BWH and FinnGen cohorts, including prevalence of cardiovascular diagnoses and summary statistics for continuous traits, LVEF is Left Ventricular Ejection fraction.

| **Covariate** | **MGH** | **BWH** | **FinnGen** |
|---|---|---|---|
| Individuals | 45,572 | 32,224 | 11,365 |
| Age in years, Mean ± SD | 53.5 ± 15.2 | 59.0 ± 15.6 | 61.0 ± 18.1 |
| Electrocardiograms | 1,094,656 | 730,052 | 115,034 |
| Echocardiogram Videos | 4,391,610 | 3,516,795 | – |
| Echocardiogram Studies | 129,424 | 88,982 | – |
| Male, n (%) | 22960 (50.4%) | 15240 (47.3%) | 4407 (38.8%) |
| LVEF, Mean ± SD | 63.3 ± 13.1 | 57.0 ± 12.1 | 54.0 ± 15.0 |
| Atrial Fibrillation During ECG | 1617 (3.55%) | 3003 (9.32%) | – |
| Atrial Fibrillation | 10403 (22.83%) | 6971 (21.63%) | 1324 (11.65%) |
| Atrioventricular Block | 1978 (4.34%) | 1529 (4.74%) | – |
| Left Bundle Branch Block | 789 (1.73%) | 378 (1.17%) | 46 (0.40%) |
| Right Bundle Branch Block | 2960 (6.50%) | 717 (2.23%) | 15 (0.13%) |
| Increased left ventricular wall thickness | 3615 (7.93%) | 3164 (9.80%) | – |
| Valve Disease | 7255 (15.92%) | 5645 (17.52%) | 472 (4.15%) |
| Aortic Stenosis | 604 (1.33%) | 238 (0.74%) | – |
| Coronary Artery Disease | 18377 (40.33%) | 12302 (38.18%) | 1158 (10.19%) |
| Myocardial Infarction | 6323 (13.87%) | 6067 (18.83%) | 529 (4.65%) |
| Obesity | 7270 (15.95%) | 4074 (12.64%) | 654 (5.75%) |
| Chronic Kidney Disease | 6082 (13.35%) | 4654 (14.44%) | 234 (2.06%) |
| Diabetes Mellitus | 9511 (20.87%) | 6961 (21.60%) | 1618 (14.24%) |
| Hypertension | 32613 (71.56%) | 21091 (65.45%) | 3458 (30.43%) |

Model development included three phases: 1) *Pretraining*: modality-specific encoders were trained separately on input ECGs and echocardiograms; 2) *Multimodal Contrastive and Supervised Training*: pretrained encoders were jointly fine-tuned in a multimodal framework that integrates contrastive representation learning with supervised objectives. At this stage, latent representations from two modalities were fused, and the combined model was simultaneously trained with contrastive and supervised functions to predict 20 cardiovascular and metabolic phenotypes; and 3) *Longitudinal Training*: The model architecture was extended with a transformer which attends to sequential representations of paired ECGs and echocardiograms of the same individual over time (**Figure 1** and **Supplement Figure 2**).

In this multi-step training approach, the second and third steps are agnostic to the first phase, such that external foundation models of ECG and echocardiography could replace our encoders as demonstrated in our downstream analyses. In addition, our approach is modular and computationally efficient, as multimodal fusion and longitudinal training could be pursued asynchronously and sequentially implemented on a single conventional GPU.

### Multimodal and Longitudinal Assessment of Cardiovascular Disease

We compared the performance of CardioWeave against unimodal snapshot (ECG-only and Echo-only) and multimodal snapshot algorithms on a diverse set of diagnostic tasks. The evaluation benchmark included 17 classification and 3 regression tasks, including the diagnosis of a broad range of cardiovascular and metabolic phenotypes such as arrhythmia and conduction disorders (atrial fibrillation as a disease diagnosis, atrial fibrillation during ECG, left and right bundle branch block, and atrioventricular block), structural heart disease (LVEF value, LVEF < 50%, LVEF < 40%, high-gradient severe aortic stenosis, any valvular heart disease, and increased left ventricular wall thickness), coronary artery disease, myocardial infarction, obesity, diabetes mellitus, hypertension, chronic kidney disease, age at the time of ECG, age at the time of echocardiography, and sex. Clinical phenotypes must be prevalent at the time of the most recent modality ascertainment. The cardiac structure and function phenotypes are anchored in time to the most recent echocardiogram, while the ECG interpretation phenotypes are derived from the most recent ECG. For all tasks, evaluation is done at the per-participant level, so each individual contributes exactly one prediction to the reported metrics.

CardioWeave achieved the highest AUROC or *R*^2^ point estimates among the four models shown in Figure 2—CardioWeave and the ECG, echocardiography and multimodal snapshot models—for 16 of 20 tasks at MGH and all 20 tasks at BWH. For classification of LVEF <40%, CardioWeave achieved an AUROC of 0.986 (95% CI, 0.982–0.989) at MGH and 0.976 (0.972–0.980) at BWH, with corresponding areas under the precision–recall curve (AUPRCs) of 0.916 (0.898–0.932) and 0.885 (0.872–0.896). For continuous LVEF estimation, *R^2^* was 0.735 at MGH and 0.525 at BWH, compared with 0.278 and 0.045 for ECG snapshot models and 0.655 and 0.362 for echocardiography snapshot models, respectively.

**Figure 2:**
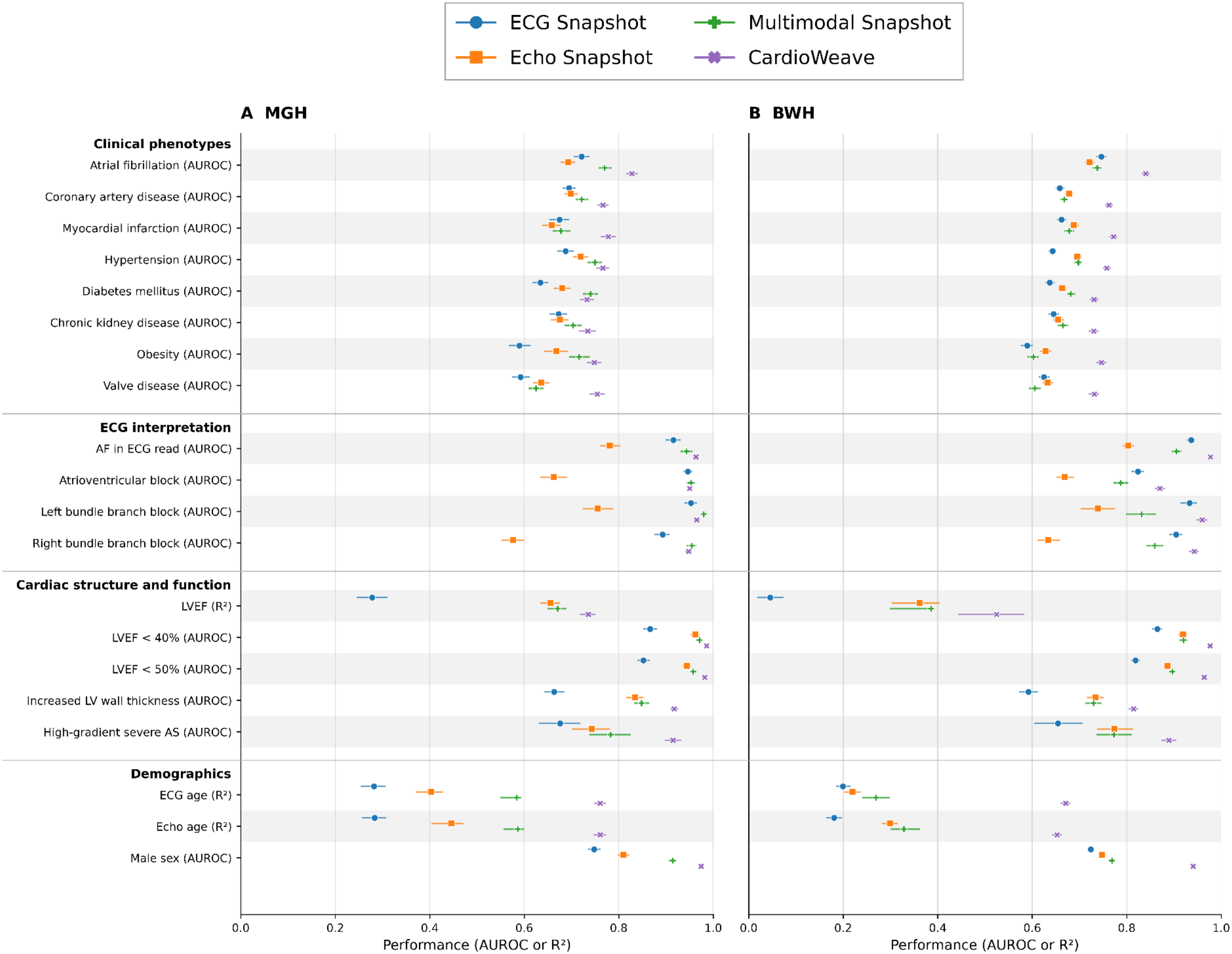
Model performance across demographic and cardiometabolic tasks. Performance of ECG-only and echo-only snapshot models, the multimodal snapshot model and the multimodal longitudinal transformer across 20 tasks in the Massachusetts General Hospital (MGH) internal test set (A) and Brigham and Women’s Hospital (BWH) external test set (B). Points indicate the area under the receiver operating characteristic curve (AUROC) for classification or coefficient of determination (R^2) for regression: age at ECG, age at echocardiography and left ventricular ejection fraction. Horizontal bars indicate 95% confidence intervals; colors and symbols identify models.

At MGH, CardioWeave also achieved higher AUROCs than the unimodal snapshot models for atrial fibrillation on ECG interpretation (CardioWeave, ECG snapshot and echocardiography snapshot: 0.964, 0.916 and 0.781, respectively), high-gradient severe aortic stenosis (0.915, 0.676 and 0.742), increased left ventricular wall thickness (0.917, 0.663 and 0.834), and myocardial infarction (0.778, 0.675 and 0.658). For estimation of age at ECG, the corresponding *R^2^* values were 0.761, 0.282 and 0.403; for sex classification, AUROCs were 0.974, 0.748 and 0.810. These advantages over the snapshot comparators were also observed at BWH (Figure 2).

When unimodal longitudinal transformers were included, CardioWeave had the highest AUROC or *R^2^* point estimates for 15 of 20 tasks at MGH and 12 of 20 tasks at BWH, indicating that its advantages were task-dependent (Supplementary Figure 4). For example, the echocardiography transformer achieved a higher *R^2^* for LVEF estimation at BWH than CardioWeave (0.564 versus 0.525). These comparisons describe observed point estimates rather than statistically established differences between models.

### Cross-Modal Assessment of Cardiovascular Disease

An important feature of our approach is its flexibility for cross-modal applications where only one modality is available at inference time. Cross-modal learning differs from conventional unimodal learning in the inclusion of both modalities at training when each encoder not only learns from input data in its own modality, but also from the complementary representations in other modalities. Therefore, the ECG encoder is trained in an echocardiogram-aware manner and vice versa. Cross-modal inference is particularly advantageous in real-world applications where availability of data from one modality might precede other modalities, such as ECGs obtained before echocardiograms (**Figure 3A**).

**Figure 3:**
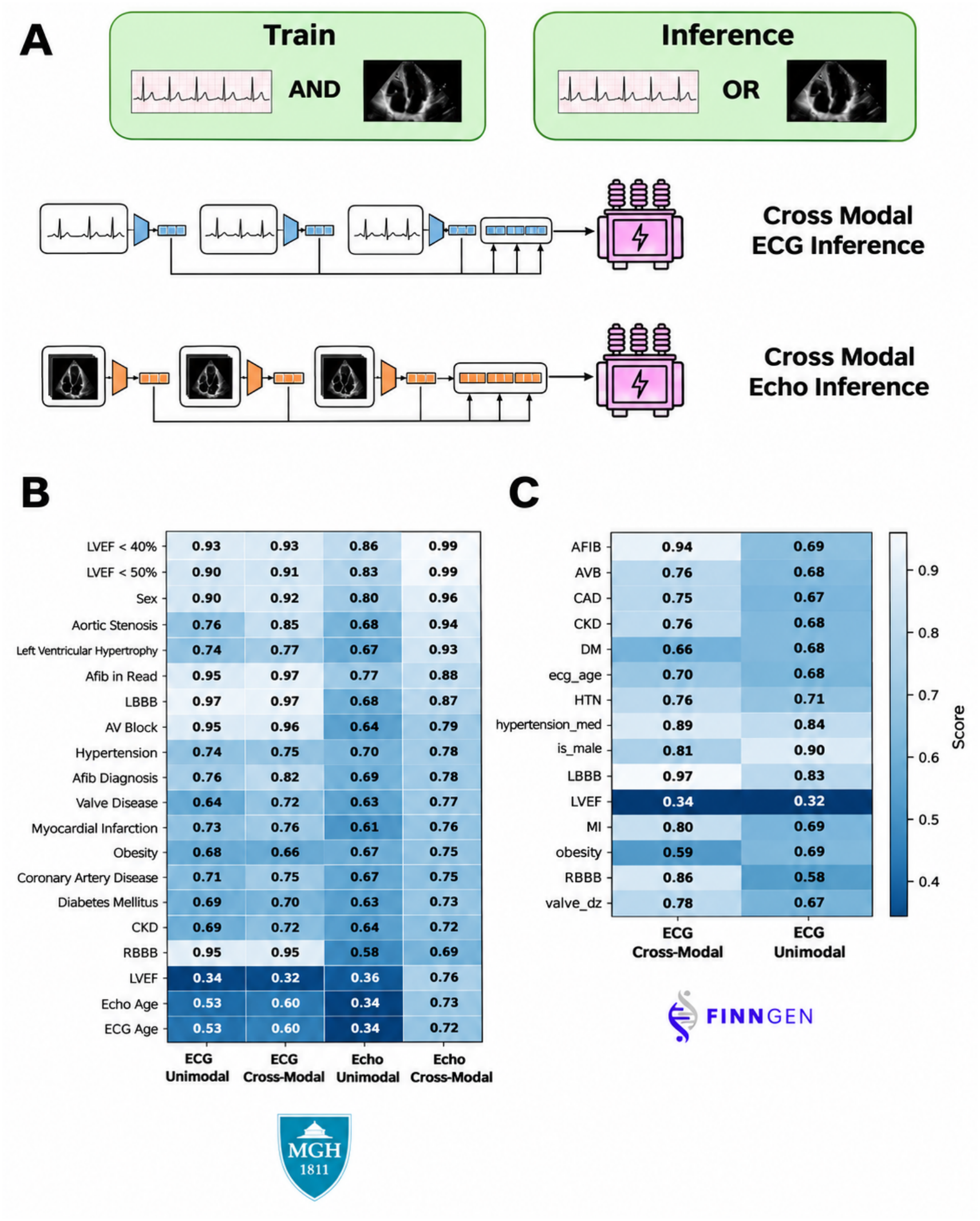
Diagnostic Performance in Cross-modal Applications. (**A**) Conceptual overview of cross-modal evaluation. Though trained jointly on paired temporal electrocardiograms and echocardiograms to capture a unified latent space, the architecture accommodates evaluation using isolated inputs from either test type alone. (**B**) Model performance metrics across 20 diagnostic tasks in the MGH test set, contrasting unimodal longitudinal models with cross-modal models derived from echocardiogram or ECG sequences. (**C**) External validation in FinnGen evaluating ECG-based predictions using unimodal versus cross-modal architectures. Point estimates represent AUROC for categorical disease traits and coefficient of determination (*R*^2^) for continuous outputs including age and ejection fraction. Darker shading denotes lower discrimination or model fit. Abbreviations: AFIB, atrial fibrillation; AVB, atrioventricular block; CAD, coronary artery disease; CKD, chronic kidney disease; DM, diabetes mellitus; HTN, hypertension; LBBB, left bundle branch block; LVEF, left ventricular ejection fraction; MI, myocardial infarction; RBBB, right bundle branch block.

We compared the performance of cross-modal encoder plus longitudinal transformer algorithms against their unimodal counterparts utilizing identical encoder architectures that were trained in a supervised manner (cross-modal ECG vs supervised ECG; and cross-modal Echo vs supervised Echo). Cross-modal models consistently outperformed unimodal models across nearly all diagnostic tasks at MGH (**Figure 3B**) and most tasks in FinnGen (**Figure 3C**). For example, discrimination of aortic stenosis from ECGs improved from an AUROC of 0.76 with unimodal longitudinal model to 0.85 with cross-modal longitudinal inference. Similarly, discrimination of increased left ventricular wall thickness from echocardiograms improved from an AUROC of 0.67 with the unimodal longitudinal model to 0.93 with cross-modal longitudinal inference.

### Temporal Context and Modality Importance

Performance gains with longitudinal and multimodal inference are variable across different diagnostic tasks. To understand the heterogeneity of these relationships, we evaluated specific contexts where temporal and multimodal inference yielded the largest improvement in model performance.

First, we assessed improvement in disease diagnosis with increasing longitudinal input size. Three distinct patterns emerged from this analysis (**Figure 4A**):

1. As the model reasons over an increasing number of longitudinal studies, disease diagnosis continues to improve in our experiments. Age at the time of ECG or echocardiography followed this pattern with model performance improving over 17% when reasoning over 10 input studies or more compared with snapshot inference.
2. Model performance modestly improves with increasing number of inputs and then reaches a plateau. Diagnosis of chronic and progressive conditions such as high-gradient severe aortic stenosis, valvular heart disease, increased left ventricular wall thickness, coronary artery disease, myocardial infarction, atrial fibrillation, obesity, hypertension, diabetes, chronic kidney disease, LVEF, and also sex followed this pattern. With increasing input length to 10 studies or more, the model performance improved between 2-8% across these predictive tasks.
3. Increasing size of longitudinal input does not improve model performance. Prediction of labels defined by physician interpretation of the latest study such as LVEF < 50%, LVEF < 40%, atrial fibrillation on the ECG read, left and right bundle branch block, and atrioventricular block followed this pattern.

**Figure 4:**
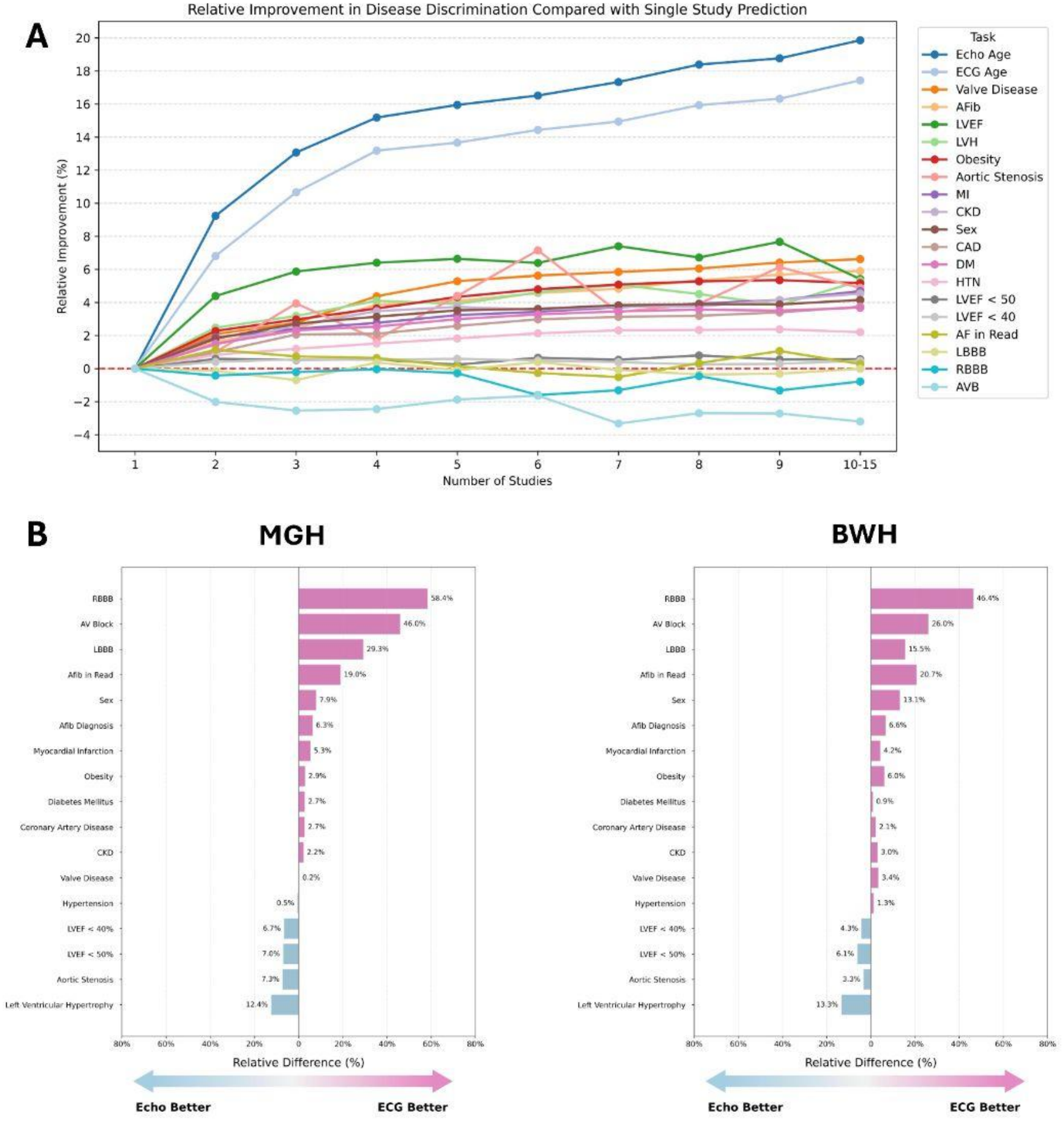
Temporal Context and Modality Importance. (A) Incremental change in diagnostic performance with increasing number of longitudinal input data compared with single instance predictions. As the model reasons over an increasing number of input ECG-echocardiograms, improvement in predictive performance is task-specific. Longitudinal context provides the largest gains for time-varying variables such as age, modest gains for aortic stenosis, valvular heart disease, LVH, CAD, MI, Afib, obesity, hypertension, diabetes, CKD, LVEF, and sex. Labels tied to the most recent study interpretations, such as LVEF < 50%, LVEF < 40%, Afib on the ECG read, LBBB, RBBB, and AVB show minimal gains. (B) Performance difference between unimodal ECG and unimodal Echo models at MGH (left) and BWH (right), highlighting the relative importance of ECGs in diagnosis of electrophysiologic conditions, such as afib and conduction disorders, and echocardiograms in diagnosis of structural and functional phenotypes, such as LVH, aortic stenosis, and reduced LVEF.

Next, we assessed the relative contribution of each modality to specific disease diagnosis. In general, unimodal ECG models outperformed echocardiography models in predicting arrhythmia and conduction disorders, such as atrial fibrillation and bundle branch block. In contrast, echocardiography models demonstrated superior performance in diagnosis of structural and functional cardiac abnormalities, such as increased left ventricular wall thickness, high-gradient severe aortic stenosis, and reduced ejection fraction. These modality-specific performance patterns were consistent across both internal and external test sets (**Figure 4B**). Similarly when comparing CardioWeave against unimodal foundation models, classification of conduction delay or block (RBBB, AVB, LBBB) had the largest relative improvement when compared to unimodal echocardiography model, while prediction of LVEF had the greatest improvement compared to unimodal ECG model. High-gradient severe aortic stenosis and valve disease showed synergistic improvements from addition of either modality (**Supplement Figure 5**).

### Integration with External Foundation Models

To evaluate the modularity and generalizability of our framework, we benchmarked our architecture against external foundation encoders of ECGs and echocardiograms (**Figure 5A**). In these experiments, we replaced our internally developed ECG encoder with two external foundation models of ECG, including ECG Autoencoder^20^ and ECG PCLR^21^. Similarly, we substituted our echocardiography encoder (Echo encoder) with two external foundation models of echocardiography, including Echo LV-DROID^16^ and EchoPrime^22^. In each set of experiments, modality-specific representations generated by external encoders were incorporated into the same downstream multimodal and longitudinal framework. Downstream training with identical optimization hyperparameters was repeated to enable fair comparison.

**Figure 5:**
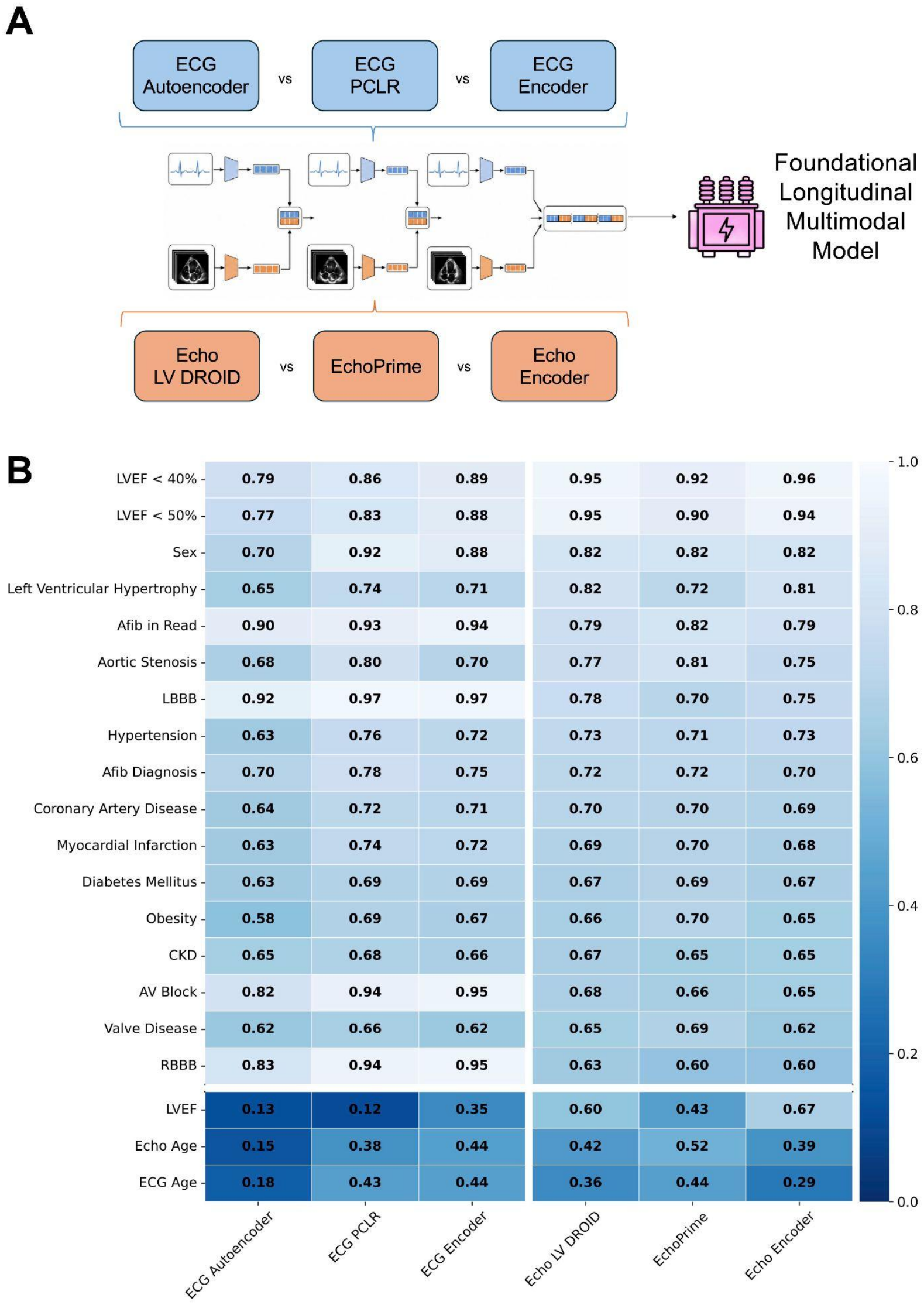
Foundation model comparison. (A) Experimental design for replacing internal ECG and echocardiography encoders with independently trained external foundation models while keeping the downstream multimodal longitudinal architecture fixed. (B) Heatmaps comparing downstream task performance across internal and external ECG and echo encoders at MGH test set. External encoders achieve broadly comparable performance, supporting the modularity of the framework and its ability to incorporate pretrained foundation models without end-to-end retraining.

Across many diagnostic tasks, external foundation encoders achieved performances comparable to, and in some cases exceeding, those of internally developed encoders (**Figure 5B**). In our ECG benchmark, the internal model “ECG Encoder” demonstrated the best performance in classification of reduced LVEF, atrial fibrillation in the ECG read, atrioventricular block, right bundle branch block, and estimation of LVEF and age. In comparison, ECG-PCLR showed the best performance in other diagnostic tasks. In our echocardiography benchmark, the internal model “Echo Encoder” demonstrated the best performance in regression of LVEF. In comparison, Echo LV-DROID and EchoPrime demonstrated similar but better performance in the other phenotypic and diagnostic tasks.

## Discussion

Leveraging over 1 million ECGs and 4 million echocardiogram videos, this study demonstrates the value of an integrated multimodal and longitudinal foundation approach for the assessment of cardiovascular disease. Across a broad range of phenotypes, including arrhythmia, structural, ischemic, and cardiometabolic conditions, CardioWeave outperformed unimodal and snapshot alternatives in our internal and validation cohorts. Performance gains were observed not only in multimodal inference from paired ECGs and echocardiograms, but also in cross-modal predictions when only one modality was available at inference time. In addition, we observed that the importance of modality and temporal context is disease-specific, and that independently pretrained foundation models can be integrated within a modular framework without requiring end-to-end retraining for each new application. These findings offer a generalizable paradigm for clinical applications of AI that more closely resembles the multimodal and longitudinal reasoning of clinicians in real-world settings.

The observed benefits of multimodal learning in our study are biologically and clinically intuitive. Cardiovascular disorders manifest across a broad range of physiological domains that are differentially captured by different diagnostic modalities. Electrical abnormalities such as atrial fibrillation, atrioventricular block, and bundle branch block are primarily reflected in electrophysiologic signals and are therefore more accurately identified by ECG-based algorithms. In contrast, structural disorders such as aortic stenosis and functional abnormalities such as reduced LVEF are more effectively captured by echocardiography models. Leveraging these modality-specific strengths, multimodal models consistently achieved performance comparable to or greater than that of the best-performing unimodal models across nearly all diagnostic tasks in our experiments. These findings highlight the complementary nature of electrical and mechanical signals and suggest that multimodal integration enables broader characterization of cardiovascular pathologies than either modality alone.

Our findings demonstrate cross-modal ECG inference substantially improves discrimination of structural phenotypes such as high-gradient severe aortic stenosis and valvular heart disease compared with conventional supervised learning at a similar sample size. In addition, cross-modal inference of echocardiograms improves performance for phenotypes traditionally associated with electrophysiologic abnormalities, such as bundle branch block and atrioventricular block. These findings suggest that multimodal training enables latent transfer of complementary information across modalities. Clinically, this flexibility is particularly important as diagnostic data are commonly obtained asynchronously in the real world, with ECG often preceding echocardiography or other imaging studies. Cross-modal learning can hence provide a practical mechanism for improving single-modality inference in the context of constraints imposed by real-world clinical workflows.

This study also highlights the emerging role of foundation models in cardiovascular medicine. Prior work has demonstrated that pretrained models derived from large ECG or echocardiography datasets can support a broad range of downstream diagnostic tasks ^23–26^. However, most existing foundation models remain limited to single-modality and snapshot inference^27^. Our framework decouples modality-specific representation learning from multimodal and longitudinal integration by operating directly on latent embeddings rather than raw inputs. This modular design allows independently trained encoders to be incorporated into a shared architecture without modification of every component for each new task. Consistent with this goal, external encoders of ECG and echocardiograms demonstrated performance comparable to our internally developed models when integrated within the same framework. This indicates that the diversity of modalities and the temporal context of available data may have a greater impact on downstream performance than specific pretraining objectives or architectural designs, as we show in our systematic evaluation of their disease-specific importance. These results support a design paradigm in which the expansion of modality coverage and temporal depth should be prioritized over incremental architectural refinements. Moreover, certain foundation models may offer advantages for specific downstream applications, potentially reflecting differences in their pretraining data; for example, EchoPrime demonstrated particularly strong performance in the classification of valvular disease and aortic stenosis. The built-in modularity in our framework offers a practical means of future integration of increasingly diverse foundation models without requiring end-to-end retraining for every new modality, application, or deployment setting.

Our work builds upon prior advances in clinical machine learning while extending beyond several important limitations of existing approaches. Previous studies have demonstrated strong performance of deep learning algorithms for detection of individual cardiovascular conditions from ECGs or echocardiograms, including prediction of reduced ejection fraction^23^, arrhythmia, cardiomyopathy, and valvular heart disease^28,29^. Other investigations have explored multimodal fusion using combinations of ECGs, echocardiography, angiography, structured EHRs, or wearable data^30^. However, many prior multimodal approaches rely on handcrafted fusion strategies, aggregate structured features, or static snapshot predictions. Similarly, longitudinal deep learning models in healthcare have largely focused on structured EHRs^11–13^ rather than high-dimensional data such as waveforms and medical imaging. Our framework, in comparison, jointly integrates raw cardiovascular modalities across time through reasoning over sequential multimodal representations. By combining multimodal fusion, longitudinal modeling, and pretrained cardiovascular foundation encoders within a unified architecture, this work advances toward more comprehensive computational representations of cardiovascular disease trajectories.

Several limitations of our work merit consideration. First, this study was retrospective and observational in nature and therefore subject to biases in data collection by clinical indication and socioeconomic confounders. Further validation across diverse health systems, practice settings, and patient populations is necessary to establish broader clinical generalizability. Our external validation in both a geographically similar cohort (BWH) and a regionally and ethnically distinct population (FinnGen) underlines the consistency of our findings. Second, disease labels relied on EHRs and physician interpretations during clinical care, which are susceptible to variable documentation practices and labeling noise. Third, availability of longitudinal data was heterogenous and dependent on care utilization patterns, which may introduce temporal biases related to access and disease severity. The cohort was designed to preferentially capture individuals with consistent healthcare utilization, increasing the quality and density of longitudinal follow-up data but potentially limiting generalizability to individuals with sparser healthcare histories^18^. Fourth, the training pipeline separates multimodal contrastive fine-tuning and longitudinal training into two stages. This approach simplifies optimization and reduces computational requirements, but may limit model capability to jointly learn cross-modal and temporal dependencies with earlier fusion. Comparison with end-to-end multimodal temporal training strategies was beyond the scope of this study, but future investigations may clarify the trade-offs between computational efficiency, optimization complexity, and potential gains in performance. Finally, the current study does not evaluate the impact of predictive AI models on clinical decision-making or patient outcomes. Prospective studies will be required to further assess the real-world utility of our model in clinical workflows.

In conclusion, this study demonstrates that multimodal and longitudinal foundation model architectures substantially improve cardiovascular disease assessment across a broad spectrum of phenotypes. By integrating latent representations from serial ECGs and echocardiograms, the proposed framework captures complementary and temporally evolving aspects of cardiovascular physiology that extend beyond isolated modalities or snapshot evaluations. The modular design of our framework enables integration of external pretrained models while preserving downstream capabilities. Collectively, these findings support a scalable and generalizable approach to leveraging AI for multimodal and longitudinal assessment of cardiovascular disease and offer a path toward future applications to continuously integrate heterogeneous patient data across modalities and time intervals.

## Methods

### Dataset and Cohort Curation

Longitudinal data from individuals receiving care at MGH were used for model development, as described previously^4,18^. These data have been used in a wide range of studies, demonstrating value in prediction of atrial fibrillation^31^, heart failure^32^, and stroke^33^ as well as diagnosis of coronary artery disease^2^, hypertension^1^, and mitral valve prolapse^34^. This study amassed 1,094,656 ECGs and 4,391,610 videos from 129,424 echocardiography studies in 45,572 unique individuals who received care at MGH between 2001-2018 for whom available EHRs spanned from 1987-2020. Each ECG was linked to the temporally nearest echocardiography study within a three-year window and the paired ECGs-echocardiograms were used for self-supervised pretraining. Demographic and clinical characteristics of this cohort were retrieved from EHRs and linked to ECGs and echocardiograms.

### Phenotype Definitions

We assessed performance of the model on 20 cardiometabolic disorders and phenotypes which included both classification and regression tasks. These phenotypes spanned arrhythmia and conduction disorders (atrial fibrillation diagnosis, atrial fibrillation on the ECG read, left and right bundle branch block, and atrioventricular block), structural heart disease (LVEF value, LVEF < 50%, LVEF < 40%, high-gradient severe aortic stenosis, valvular heart disease of any kind, and increased left ventricular wall thickness), coronary artery disease, myocardial infarction, diabetes mellitus, hypertension, obesity, chronic kidney disease, age at the time of electrocardiography, age at the time of echocardiography, and sex. Area under the receiver operating characteristic (AUROC) and coefficient of determination (*R*^2^) are presented in forest plots as measures of model discrimination in classification tasks and global fit of the model in regression tasks, respectively.

Complete phenotypic data were available for 45,572 individuals and were used for supervised fine-tuning. These phenotypes were ascertained from demographic data (age and sex), study measurements and reports (LVEF, aortic stenosis, increased left ventricular wall thickness, atrial fibrillation on the ECG read, bundle branch block, and atrioventricular block), and disease diagnosis codes (other phenotypes) as described previously^18^. The labels for atrial fibrillation in the ECG read, left and right bundle branch block, and atrioventricular block were derived from ECG metadata. Increased left ventricular wall thickness was defined with sex specific thresholds of 14 mm for males and 13 mm for females on either LV posterior wall thickness or LV septal wall thickness. High-gradient severe aortic stenosis was ascertained from transaortic mean pressure above 40 mmHg on echocardiography. In addition to the 20 tasks focussed on in this study, we considered an expanded list of 5 additional labels in exploratory analyses, including finer LVEF grading (binary classification at additional thresholds at 30%, 35%, 45%, and 55%), and use of anti-hypertensive medications. Diagnostic performance on the extended list of phenotypes is presented in **Supplemental Figures 6-7** and **Supplemental Figures 12-13**.

### External Validation

We externally validated CardioWeave at BWH and FinnGen. MGH and BWH are both part of the Mass General Brigham healthcare system which contains a unique Enterprise Master Patient Index (EMPI) system to identify duplicate patients across hospitals. Using these EMPI numbers we excluded from the BWH cohort any overlapping patients used in the MGH cohort. Remaining data from BWH included 730,052 ECGs and 3,516,795 echocardiogram videos from 88,982 echocardiography studies from 32,224 unique individuals. BWH serves a patient population drawn from a geographic area similar to that of MGH, providing a best-case estimate of model generalizability. To assess generalizability across more diverse populations and geographic settings, we externally validated our model in the FinnGen cohort^35^. FinnGen is a nationwide biobank study that links genomic data with longitudinal EHRs for approximately 10% of the population in Finland. Raw ECG data linked to EHRs were available for a subset of FinnGen participants through the EA3 Pilot Study, a deep phenotyping project nested within the broader FinnGen cohort. A total of 115,034 ECGs from 11,365 individuals were included in the FinnGen external validation cohort. The cohort flow diagram for these datasets is shown in **Supplement Figure 1**, additional characterization of FinnGen dataset in **Supplement Table 2,** and histograms of data acquisition in **Supplement Figure 3.**

### Pre-training Unimodal Models

Several pre-training techniques have been used for development of ECG and echocardiography foundation models. Previous studies in this domain used auto-encoding^15^, contrastive learning over patient or modality^21,36^, data augmentations^26,37^, and masking^38^ to build representations of ECGs^39,40^. In echocardiography, multitask supervision^16,23^, view classification and echocardiography report contrastive learning^25,41^ have been used to train foundation models of echocardiograms^22,23^. In this study, we pretrained an ECG encoder using the architecture and initialized weights of an autoencoder that we had previously developed to predict approximately 1,600 disease phenotypes^15,20^. We also pretrained an encoder of echocardiograms based on the MoviNet V3 architecture^42^ and initialized the model with weights from our previously developed LV-DROID network, a three-dimensional deep learning model for predicting cardiac structure and function^16^. The architectures of these encoders are presented in **Supplement Figure 8**. Video-level predictions from echocardiograms were aggregated into study-level predictions with transformers. We assessed the diagnostic performance of these encoders with alternative and externally trained encoders, as described below (Section External Foundation Models).

### Contrastive Fusion and Supervised Training

We evaluated four different fusion techniques, including concatenation, averaging, dropout, and the Kronecker product to fuse representations of ECGs and echocardiograms (**Supplement Figure 9**). These four fusion techniques were compared on prediction of LVEF in multimodal and cross-modal experiments (**Supplement Table 3**). Multimodal fusion through concatenation, averaging, and the Kronecker product yielded comparable results, with concatenation nominally achieving the highest multimodal performance, but all three techniques showed reduced performance in cross-modal benchmark. Fusion by dropout, which injects randomness into the fusion process, demonstrated superior performance in cross-modal tasks. We ultimately selected concatenation as the fusion strategy across all experiments in this study to maintain consistency and comparability.

Given a pair of unimodal foundation models for ECGs and echocardiograms in the multimodal training phase, we applied self-supervision via a multimodal contrastive loss, coupled with supervised fine-tuning to predict 20 cardiovascular and metabolic target phenotypes. Paired embeddings were L2-normalized, and pairwise cosine similarities were computed across each minibatch. Similarities were multiplied by a learnable positive scale, *e^t^*, with *t* initialized to zero, and converted to matching probabilities using a softmax in each direction. A symmetric contrastive loss was calculated using categorical cross-entropy, treating matched pairs as positives and other pairs within the minibatch as negatives. The two directional losses were averaged, normalized by minibatch size, and multiplied by 0.1 before being added to the overall training objective. Classification tasks were optimized using cross entropy loss, while regression tasks used mean squared error. The contrastive loss was added to the overall loss term, with the loss balancing weight of 0.1 on the contrastive loss similar to our previous work on cross-modal representation learning of cardiovascular state^36^. The initial learning rate was set to 2e-5 and learning rate decay of 0.5 was applied after 3 epochs without validation loss improvement. The training was terminated after 10 epochs with no improvement in validation loss. Model training continued for approximately 24 hours on a single T4 NVIDIA GPU with a batch size of 4. Contrastive and supervised losses were simultaneously monitored during training to assure no task-specific overfitting that could be masked in the overall loss (**Supplement Figure 10**).

### Longitudinal Training

Using the multimodally trained encoders, the entire set of ECGs and echocardiograms were encoded to obtain latent representations of input studies. We then serialized longitudinal representations of ECGs and echocardiograms into parquet files for longitudinal training. These serialized representations preserve the relative temporal intervals between successive studies, enabling the model to account for both the sequence and timing of observations. At this stage, we indexed the patient trajectory timeline on new echocardiography studies and paired each new echocardiogram with the nearest ECG within a three-year interval as described before. Longitudinal representations of both modalities for each individual were then used to train a transformer with the same supervised fine-tuning function used in the previous phase of training. The transformer architecture is presented in **Supplemental Figure 11**.

In sensitivity analyses, we compared the transformer-based strategy with simpler mathematical functions for longitudinal diagnostic reasoning. In these experiments, we initially compared arithmetic means, medians, and maximum functions applied to longitudinal multimodal predictions against instance-level predictions across all diagnostic tasks. These comparisons showed similar performance between arithmetic mean and median with both consistently outperforming snapshot models on all tasks (**Supplement Figure 12**). Even the maximum predictions outperformed single-instance inference by a similar margin, although longitudinal aggregation through max led to a large drop in performance in some diagnostic tasks. We then compared the longitudinal aggregation with transformers with median on unimodal ECG, unimodal echocardiography, and multimodal ECG+echocardiography diagnostic tasks (**Supplement Figure 13**). In these analyses, transformer-based longitudinal predictions outperformed median aggregations in some but not all cases. For consistency, we selected a transformer approach for temporal aggregation of longitudinal data in all experiments presented in this study. The relative contributions from multimodal integration vs longitudinal integration are disentangled in **Supplement Figure 4**, where we compare snapshot models against unimodal longitudinal transformers and multimodal longitudinal transformers.

We also evaluated improvement in diagnostic performance of the multimodal model across an increasing size of longitudinal input data. Improvement in model performance was assessed as incremental change in AUROC or coefficient of determination, where appropriate, with increasing number of input paired ECG-echocardiograms. The results are presented as multi-series line charts across diagnostic tasks.

### Cross-modal Evaluation

Multimodal training allows cross-modal inference when only one modality is available at inference time. In cross-modal applications, the model is trained in a multimodal fashion with both encoders and the transformer having access to representations of both modalities during training. However, only one encoder is activated at inference and the transformer only uses embeddings from one modality along with modality-specific metadata such as the date of observation, view labels, and view confidence. In these experiments, we compared each cross-modal model against its unimodal comparator (cross-modal ECG vs. unimodal ECG, and cross-modal echo vs. unimodal echo) with an identical encoder architecture that was trained in a supervised fashion.

### Modality Importance Analysis

We assessed the relative contribution of each modality to disease diagnosis by comparing the performance of ECG vs echo unimodal models in diagnosing each corresponding disease. In these analyses, AUROC for classification tasks and coefficients of determination for regression tasks were used as the measure of model performance. Snapshot ECG-based models were compared with snapshot Echo-based models for each respective task. The differential performance of the two models was calculated and charted as bar plots in both MGH and BWH test sets.

### External Foundation Models

To evaluate the impact of pretraining in downstream tasks, we compared our pretrained encoder with open-source foundation models of ECG and echocardiograms. In these experiments, we compared our pretrained ECG encoder with ECG autoencoder^20^ and ECG PCLR encoder^21^. Notably, these two ECG encoders are trained on separate datasets that have partial overlap with the cohort used to train our internal ECG encoder. We also compared our echocardiogram encoder against the original Echo LV-DROID^16^ and the externally-trained EchoPrime^22^. In addition, we trained two encoders using a purely supervised regimen to further assess the impact of fine-tuning vs training from scratch (supervised ECG model and supervised Echo model, **Supplement Figures 6 and 7**). Our experiments demonstrated relatively consistent performance across different pretraining regimes and architectural backbones.

### Statistical analysis

Classification performance was summarized using AUROC and AUPRC, and regression performance using R². Confidence intervals were estimated by nonparametric percentile bootstrap resampling of evaluation observations. For each replicate, n row indices were sampled independently with replacement from the n observations in the evaluated truth and prediction arrays. The same indices were applied to both arrays, preserving each truth-prediction pair, and the metric was recomputed on the resampled observations. Interval limits were 2.5% and 97.5% of the bootstrap scores, calculated using NumPy percentile.

**Figures 2** and **Supplement Figure 4** display the 95% interval bounds exported for each model and task. Because each participant contributed one prediction to each task-specific evaluation set, resampling evaluation rows was equivalent to resampling participants.

## Computing Software and Hardware

Analyses were implemented in Python using the Broad Institute’s ML4H github repo version 0.1.4 and the associated docker file. The software environment includes PyTorch 2.2.2, TensorFlow 2.19.0, Ray 2.55.0 for hyperparameter optimization, and NumPY 1.26.4. Transformer configurations varied in learning rate, attention heads, depth, width and sequence length (**Supplementary Table 4**). Computing resources included NVIDIA V100 GPUs with 40 GB memory for echo video encoder training and the NVIDIA T4 GPUs with 16 GB memory for ECG, multimodal and longitudinal transformer training.

## Ethics Statement

This study received approval from the Mass General Brigham Institutional Review Board (IRB protocol #2017P001650). All data, including EHRs, ECGs, and echocardiograms with their corresponding measurements and reports were anonymized before processing and model development. Since this study was limited to retrospective analysis of clinical data, the IRB waived the need for informed consent from participants.

## Author Contribution

S.F.F. and A.A.N. are co-first authors and jointly conceived of the study and drafted the manuscript. S.F.F. lead model development, training and hyper-parameter optimization. A.A.N., S.K. contributed to study design, visualization, and statistical analysis. V.D.S. performed the FinnGen analysis and T.S. generated the echo LV-DROID latent spaces. C.A., A.P., J.E.H., M.M., and P.T.E. performed critical reviews. All authors discussed the results, contributed to the final work, and have provided final approval of the completed version.

## Data availability

The MGH and BWH electrocardiogram and echocardiogram datasets used in this study contain protected health information and are not publicly available because of institutional privacy, regulatory, and data-use restrictions. De-identified aggregate results supporting the main findings are provided in the manuscript and Supplementary Material. Access to MGH or BWH source data may be requested through the appropriate Mass General Brigham institutional data-access processes and will require institutional review board approval, data-use agreements, and compliance with applicable privacy regulations. FinnGen data are available to approved researchers through the FinnGen data-access process and are subject to FinnGen access policies and participant-consent restrictions. Registry-derived FinnGen disease definitions were obtained through the Risteys system.

## Code availability

Code for ECG preprocessing, model inference, longitudinal sequence construction, and evaluation will be made available upon publication at the ML4H GitHub repository. The CardioWeave model training code is available at the ML4H model zoo repository, and the containerized deployment workflow used for external validation is available in the ML4H Docker repository. Model checkpoints for the snapshot cross-modal encoders and the longitudinal transformer will be released upon publication where permitted by institutional and data-use restrictions.

## Supplementary Material

**Supplement Table 1:** Characteristics of MGH train test and validation sets. Baseline demographic and clinical characteristics for the internal MGH cohort, including prevalence of cardiovascular diagnoses and summary statistics for continuous traits.

| **Covariate** | **MGH Train** | **MGH Test** | **MGH Validation** |
|---|---|---|---|
| n | 36,463 | 4,546 | 4,563 |
| Age (years), Mean ± SD | 53.41 ± 15.24 | 53.60 ± 14.88 | 53.59 ± 15.25 |
| Male, n (%) | 18408 (50.48%) | 2218 (48.79%) | 2334 (51.15%) |
| Left Ventricular Ejection Fraction, Mean ± SD | 63.27 ± 13.10 | 63.17 ± 13.12 | 63.34 ± 13.25 |
| Atrial Fibrillation During ECG | 1282 (3.52%) | 168 (3.70%) | 167 (3.66%) |
| Atrial Fibrillation | 8309 (22.79%) | 1012 (22.26%) | 1082 (23.71%) |
| Aortic Stenosis | 495 (1.36%) | 50 (1.10%) | 59 (1.29%) |
| Atrioventricular Block | 1596 (4.38%) | 192 (4.22%) | 190 (4.16%) |
| Coronary Artery Disease | 14672 (40.24%) | 1860 (40.92%) | 1845 (40.43%) |
| Chronic Kidney Disease | 4806 (13.18%) | 613 (13.48%) | 663 (14.53%) |
| Diabetes Mellitus | 7562 (20.74%) | 963 (21.18%) | 986 (21.61%) |
| Hypertension | 26138 (71.68%) | 3223 (70.90%) | 3252 (71.27%) |
| Hypertension Medication | 24998 (68.56%) | 3120 (68.63%) | 3122 (68.42%) |
| Left Bundle Branch Block | 642 (1.76%) | 73 (1.61%) | 74 (1.62%) |
| Increased left ventricular wall thickness | 2878 (7.89%) | 364 (8.01%) | 373 (8.17%) |
| Myocardial Infarction | 5061 (13.88%) | 637 (14.01%) | 625 (13.70%) |
| Obesity | 5859 (16.07%) | 684 (15.05%) | 727 (15.93%) |
| Right Bundle Branch Block | 2387 (6.55%) | 290 (6.38%) | 283 (6.20%) |
| Valve Disease | 5890 (16.15%) | 701 (15.42%) | 664 (14.55%) |

**Supplement Table 2:** FinnGen Dataset. Basic characteristics and disease status for 11,390 Central Finland Biobank participants with ECGs in FinnGen, before QC only 11,365 individuals had ECGs which passed QC for inclusion in our study.

| Basic characteristics |  |
|---|---|
| Number of participants | 11390 |
| Age at first ECG (SD) | 54.08 (14.85) |
| Age at death or end of follow-up (SD) | 65.51 (16.10) |
| Female sex (%) | 6982 (61.3%) |
| History of diseases at time of first ECG (%) |  |
| Heart failure [I9_HEARTFAIL] | 191 (1.7) |
| Atrial fibrillation or flutter [I9_AF] | 416 (3.7) |
| Myocardial infarction, revascularization or unstable angina [I9_CHD] | 516 (4.5) |
| Myocardial infarction [I9_MI] | 228 (2) |
| Stroke, excluding subarachnoid hemorrhage [I9_STR) | 179 (1.6) |
| Ischemic stroke, excluding all hemorrhages [I9_STR_EXH] | 160 (1.4) |
| Hypertension [I9_HYPTENS] | 2206 (19.4) |
| Type 1 diabetes [E4_DM1] | 151 (1.3) |
| Type 2 diabetes [E4_DM2] | 988 (8.7) |
| Incident diseases after first ECG (%) |  |
| Heart failure [I9_HEARTFAIL] | 582 (5.1) |
| Atrial fibrillation or flutter [I9_AF] | 1351 (11.9) |
| Myocardial infarction, revascularization or unstable angina [I9_CHD] | 1892 (16.6) |
| Myocardial infarction [I9_MI] | 465 (4.1) |
| Stroke, excluding subarachnoid hemorrhage [I9_STR) | 574 (5) |
| Ischemic stroke, excluding all hemorrhages [I9_STR_EXH] | 518 (4.5) |
| Hypertension [I9_HYPTENS] | 2213 (19.4) |
| Type 1 diabetes [E4_DM1] | 46 (0.4) |
| Type 2 diabetes [E4_DM2] | 1301 (11.4) |

For each disease, history of incident disease and incident disease status was determined based on the age at the first available ECG and the age at first diagnosis of the disease.

**Supplement Table 3:** Fusion method LVEF comparison in MGH Test Set. Comparison of dropout, concatenation, averaging, and Kronecker-product fusion strategies for left ventricular ejection fraction prediction in the MGH validation set. Concatenation and related deterministic fusion methods perform best for multimodal inference, whereas dropout fusion provides stronger cross-modal performance.

| **Evaluation** | **Dropout** | **Concat** | **Average** | **Kronecker** |
|---|---|---|---|---|
| Multimodal | .61 | .79 | .78 | .78 |
| CrossModal | .71 | .64 | .66 | .69 |

**Supplement Table 4:** Transformer fusion hyperparameter optimization. Summary of transformer configurations evaluated during longitudinal fusion model selection, including number of attention heads, learning rate, dropout rate, embedding dimensions, layer depth, scalar features, model size, training time, and validation loss.

| **Attention heads** | **Learning rate (×10<sup>−5</sup>)** | **Dropout rate** | **Embed** | **Layers** | **Scalar** | **Size** | **Total time (s)** | **Validation loss** |
|---|---|---|---|---|---|---|---|---|
| 4 | 6.188 | 0.2529 | 16 | 8 | 16 | 256 | 5,182.42 | 7.3272 |
| **2** | **7.994** | **0.0309** | **64** | **6** | **8** | **64** | **4,799.68** | **6.5788** |
| 2 | 3.599 | 0.0410 | 16 | 4 | 4 | 64 | 4,832.43 | 7.4703 |
| 4 | 6.630 | 0.0870 | 64 | 6 | 4 | 256 | 5,067.75 | 6.6211 |
| 4 | 2.175 | 0.1549 | 16 | 2 | 16 | 16 | 4,776.43 | 8.1305 |
| 4 | 7.330 | 0.1699 | 16 | 4 | 8 | 256 | 4,927.88 | 7.0622 |

**Supplement Figure 1:**
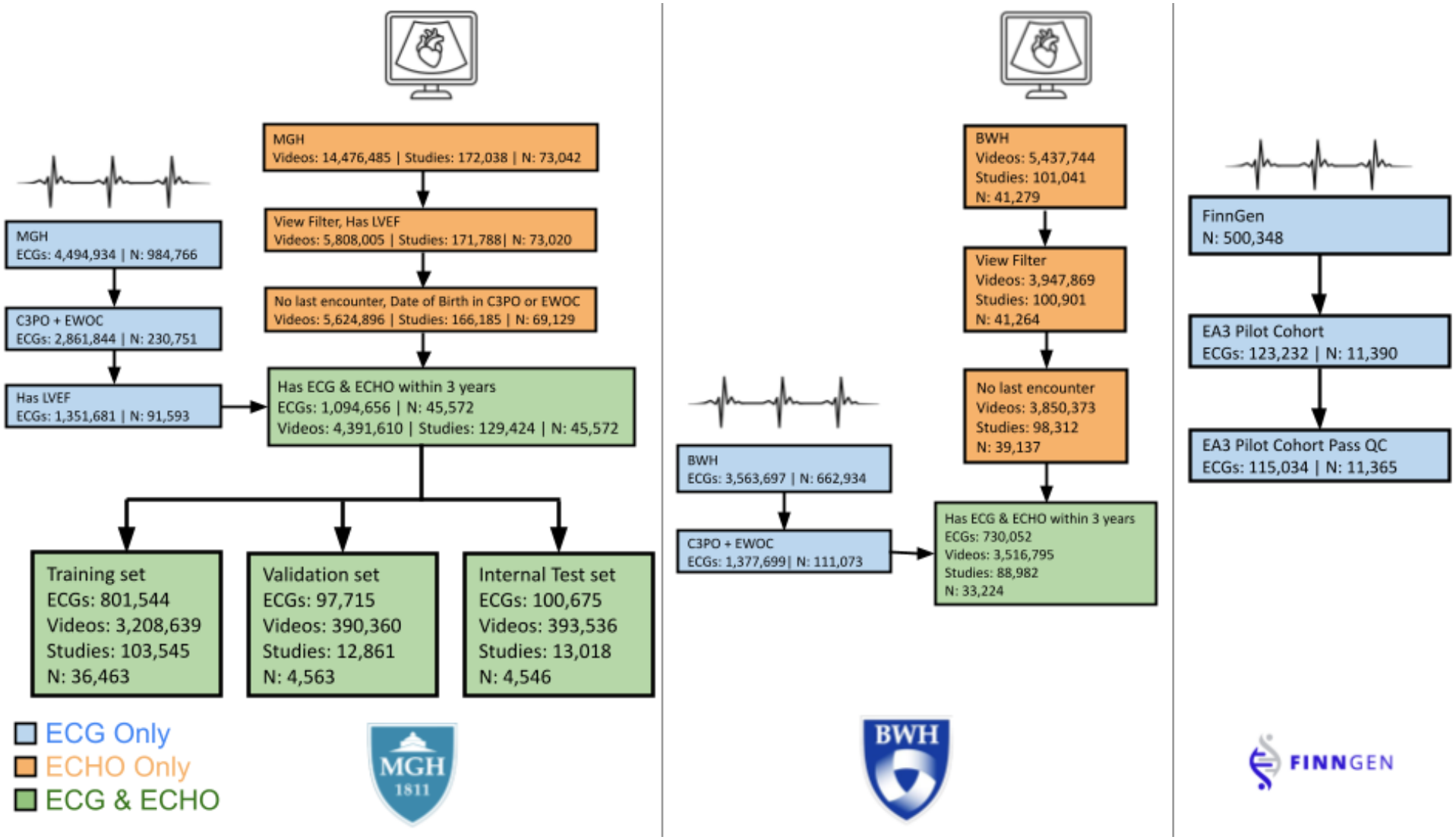
Cohort Flow Diagram. Diagram showing construction of the internal MGH cohort, external BWH validation cohort, and FinnGen ECG validation cohort. The diagram tracks available ECGs, echocardiography studies and videos, paired ECG–echo records, and individuals retained for multimodal, cross-modal, and external validation analyses.

**Supplement Figure 2:**
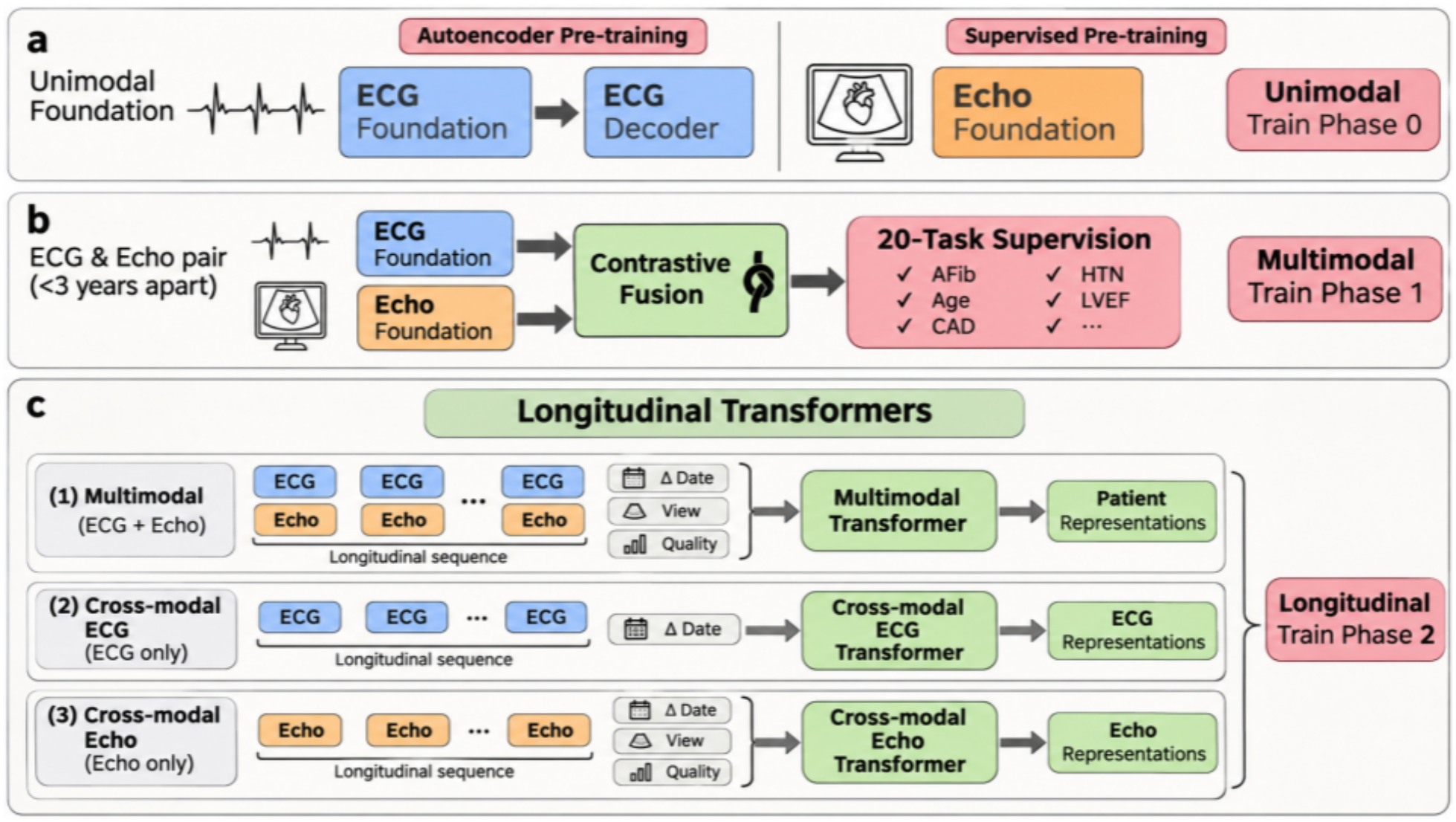
CardioWeave architecture and three-phase training. (a) Unimodal pretraining of ECG and echocardiography encoders. (b) Multimodal contrastive and supervised training using paired ECG–echocardiogram studies. (c) Three longitudinal architectures: a multimodal transformer integrating paired ECG and echocardiography embeddings with temporal, view and quality metadata; a cross-modal ECG transformer using ECG embeddings and temporal metadata; and a cross-modal echocardiography transformer using echocardiography embeddings with temporal, view and quality metadata.

**Supplement Figure 3:**
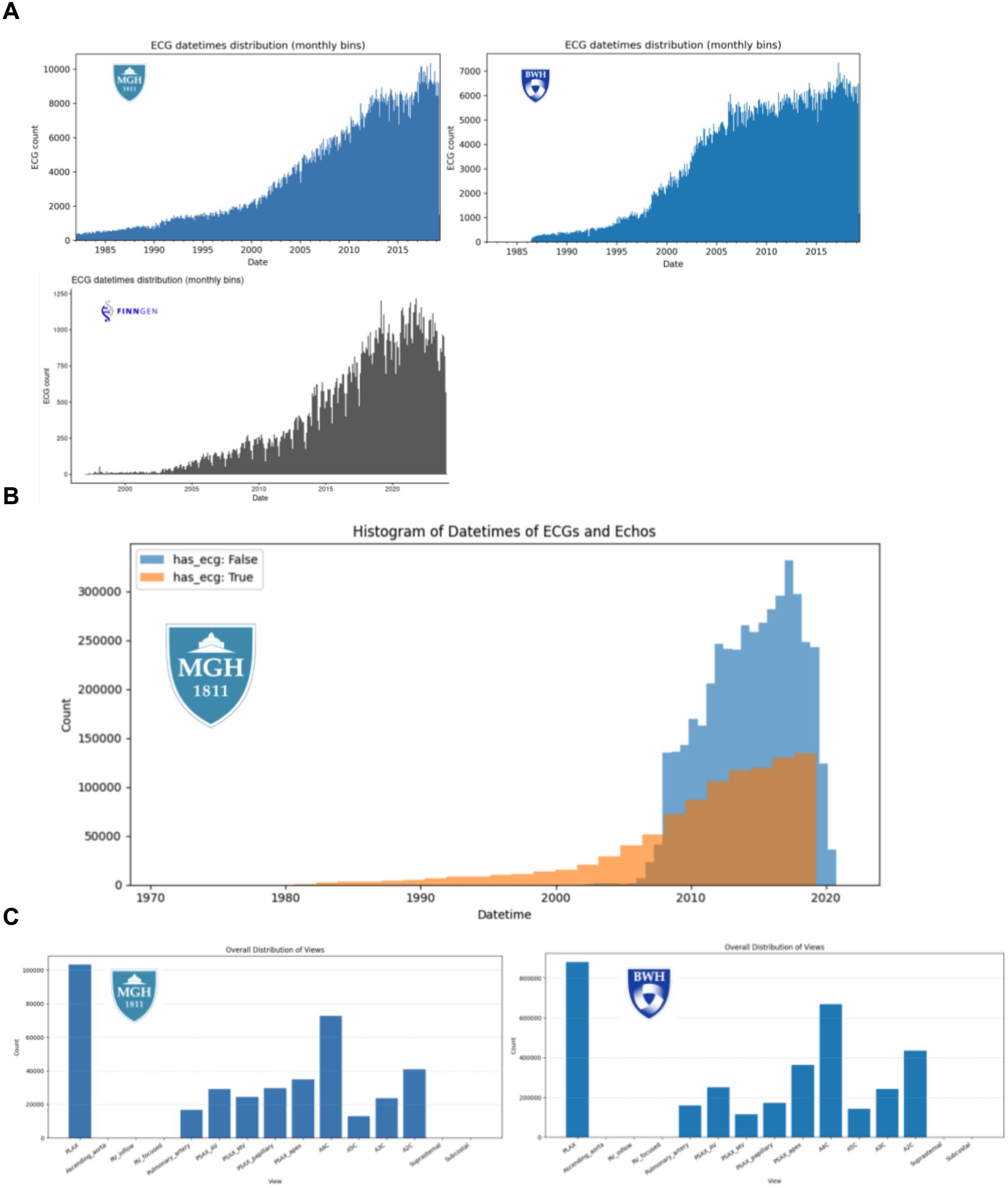
Temporal and View Distributions. Histograms of ECG (**A**) and echocardiography (**B**) acquisition dates and distributions of echocardiographic view types (**C**) across cohorts. These plots characterize the temporal coverage of the datasets and the composition of echo views available for model training and validation.

**Supplement Figure 4:**
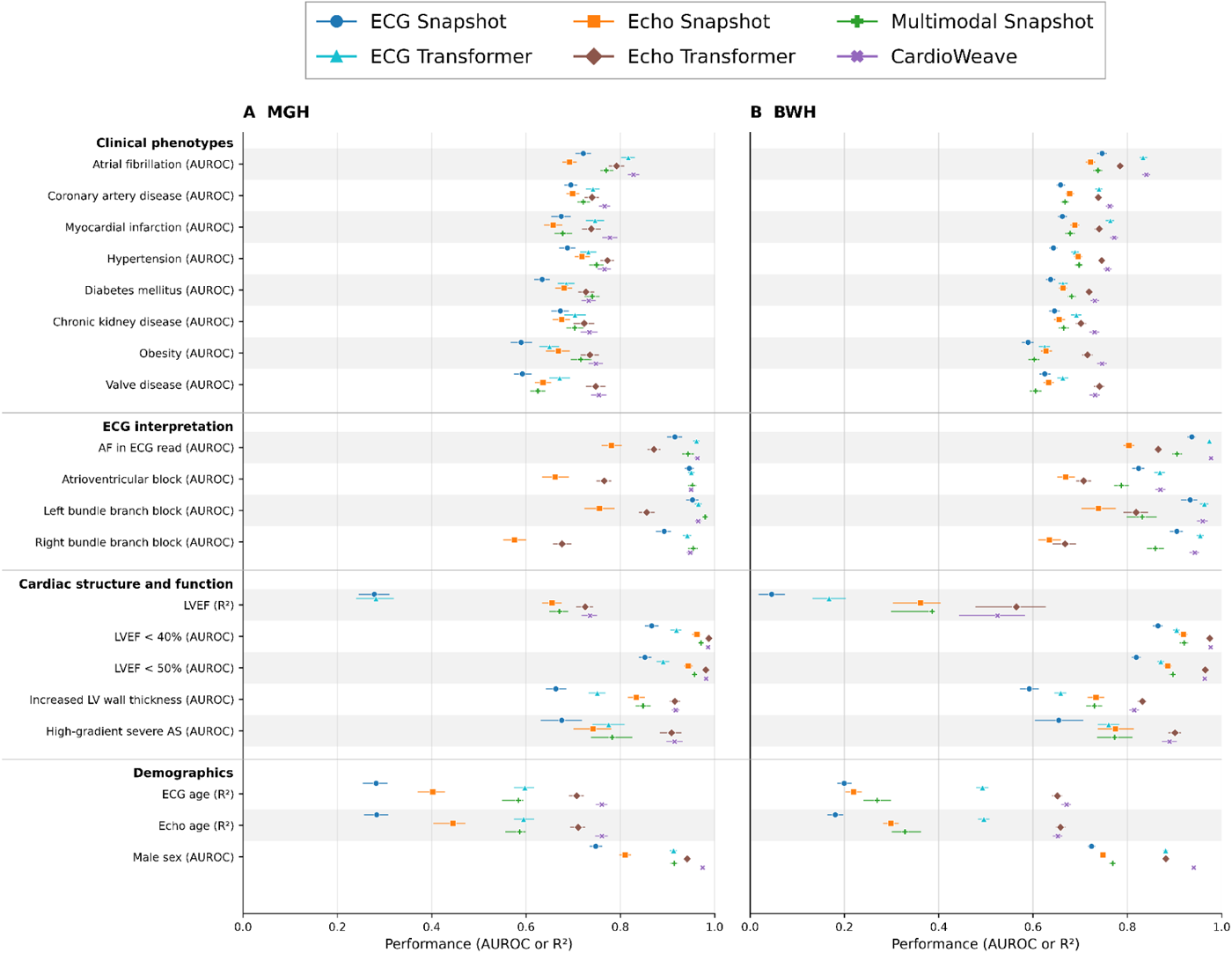
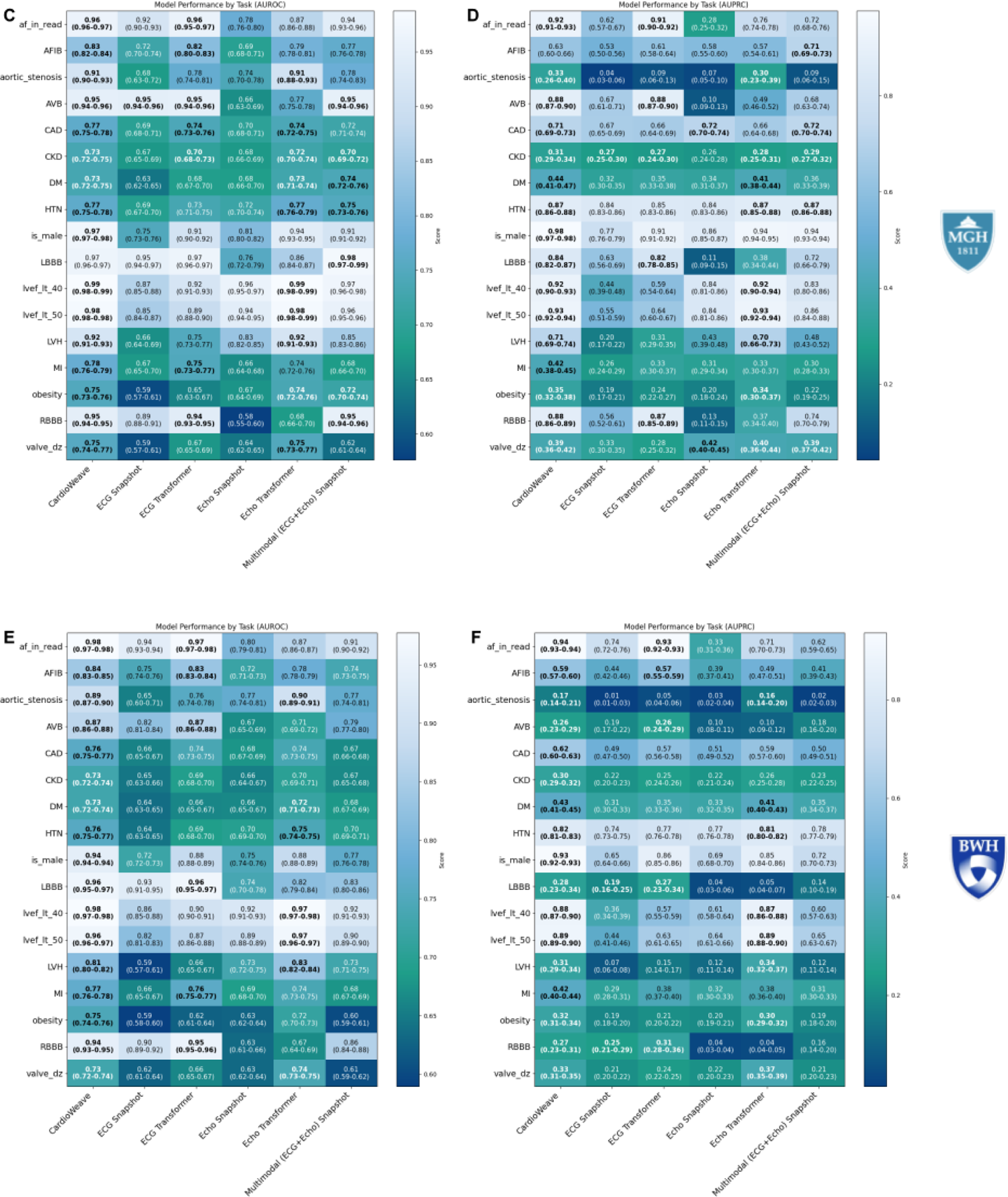
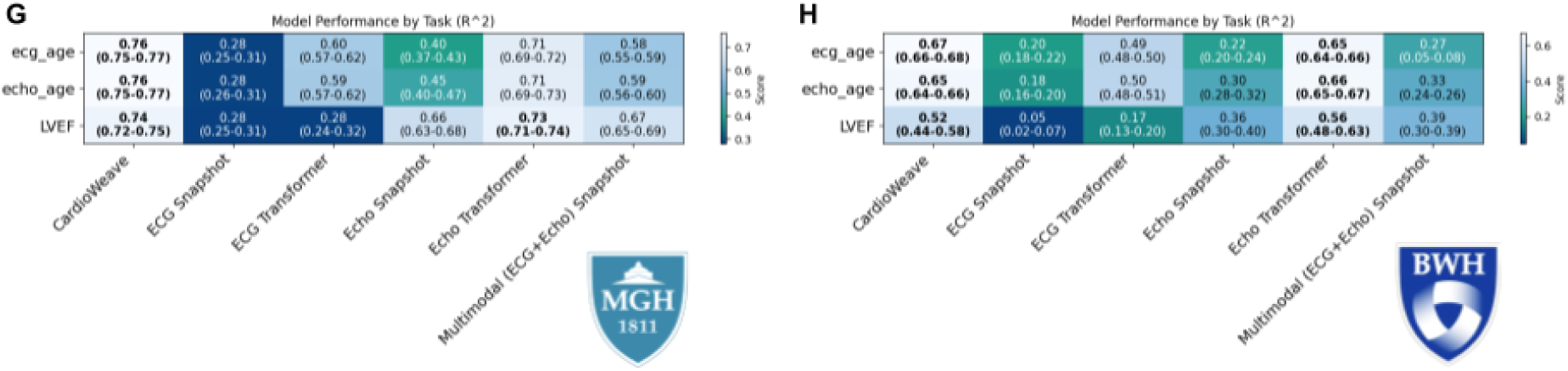
Results. Performance of six models—ECG-only, echo-only and multimodal models, each using snapshot or longitudinal transformer inference—at MGH (**A**) and BWH (**B**). Points indicate AUROC for classification or *R^2^* for regression; horizontal bars indicate 95% confidence intervals. Task ordering and category groupings match Figure 2, with ECG and Echo Transformer models added to the comparison. Colors and symbols identify models. Heatmaps compare area under the receiver operating characteristic curve (**C**) and under the precision recall curve (**D**) in MGH. Heatmaps compare area under the receiver operating characteristic curve (**E**) and under the precision recall curve (**F**) in BWH. (**G**) Heatmaps comparing R^2 in MGH (**G**) and BWH (**H**). The multimodal longitudinal model generally achieves the highest performance, with task-specific variation reflecting differences in modality relevance and label definition.

**Supplement Figure 5:**
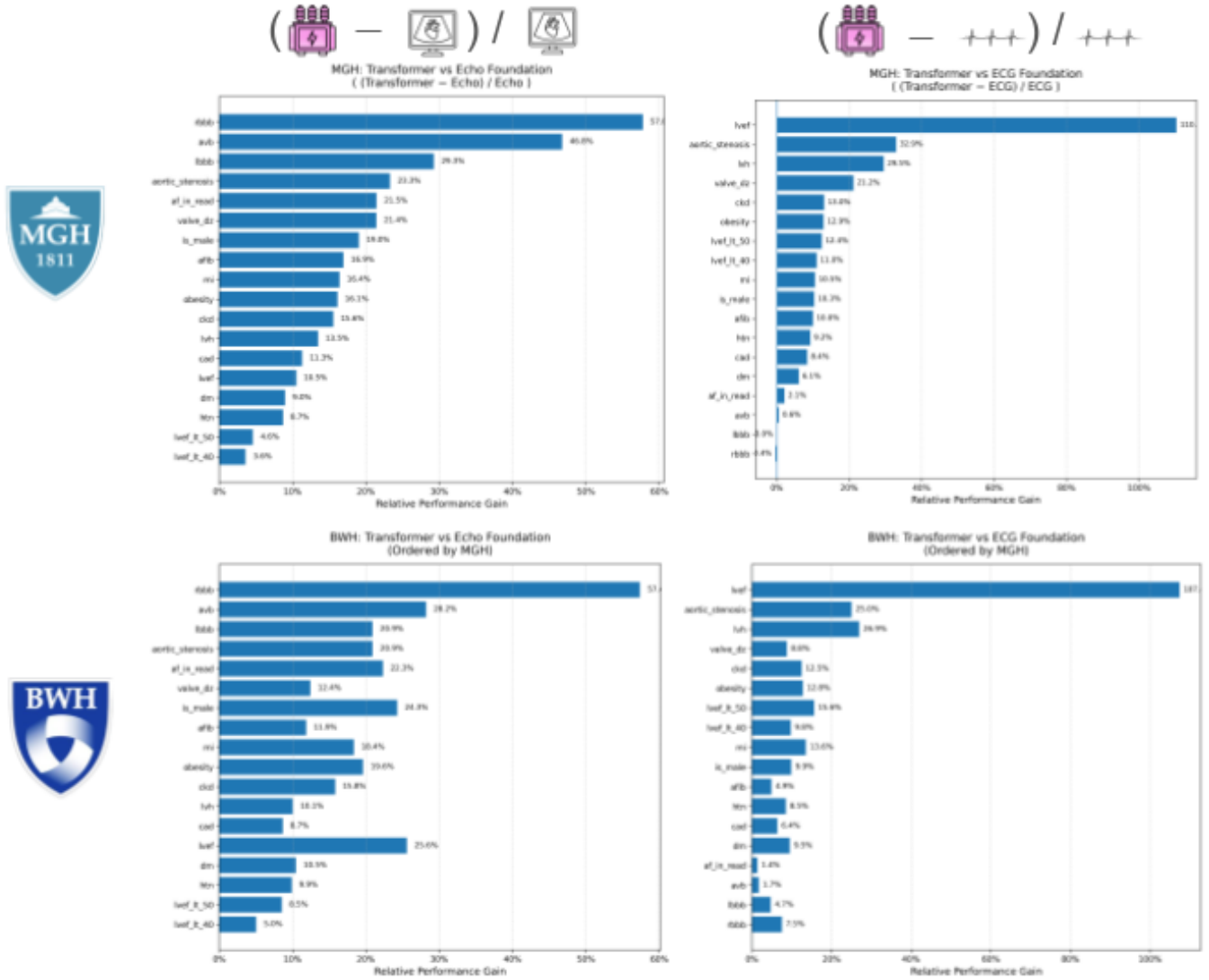
Longitudinal multimodal transformer vs unimodal foundations. Relative improvement of the longitudinal multimodal transformer as compared to the echo (left) and the ECG (right) in MGH (top) and (BWH). Diseases are sorted by improvement in MGH for each modality. The electrophysiological blocks (RBBB, AVB, LBBB) have the highest improvements when compared to Echo unimodal foundation, while LVEF has the greatest improvement from the ECG unimodal foundation. Aortic stenosis and valve disease show synergistic improvements from either modality. In contrast, the LVEF cutoffs and bundle blocks show modest benefit from multimodal longitudinal integration.

**Supplement Figure 6:**
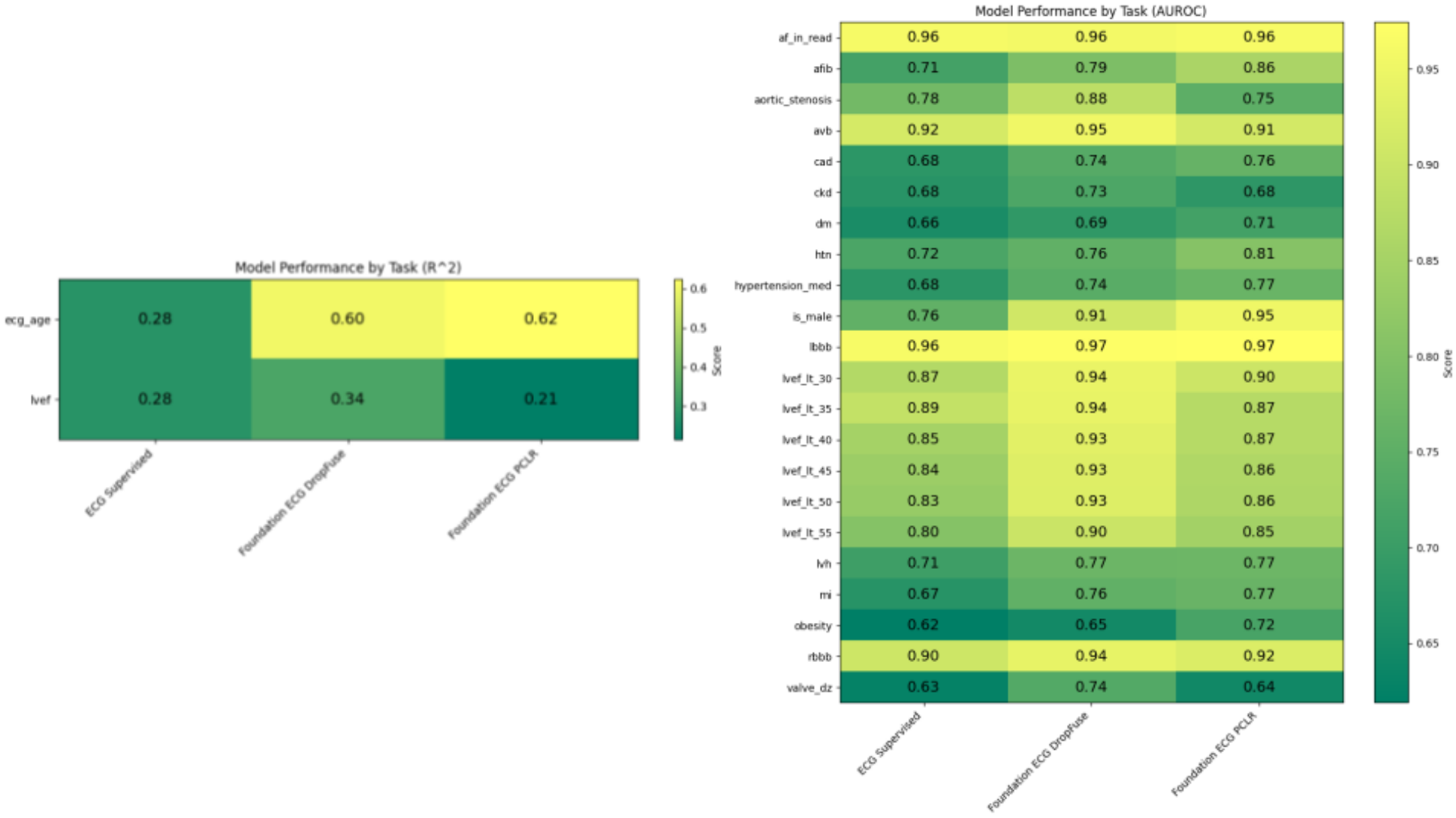
Unimodal ECG foundation comparisons. Performance comparison of internal and external ECG foundation models across downstream cardiovascular prediction tasks. The heatmaps show that pretrained ECG encoders provide robust representations across multiple phenotypes, with modest task-specific differences between encoder architectures and pretraining strategies.

**Supplement Figure 7:**
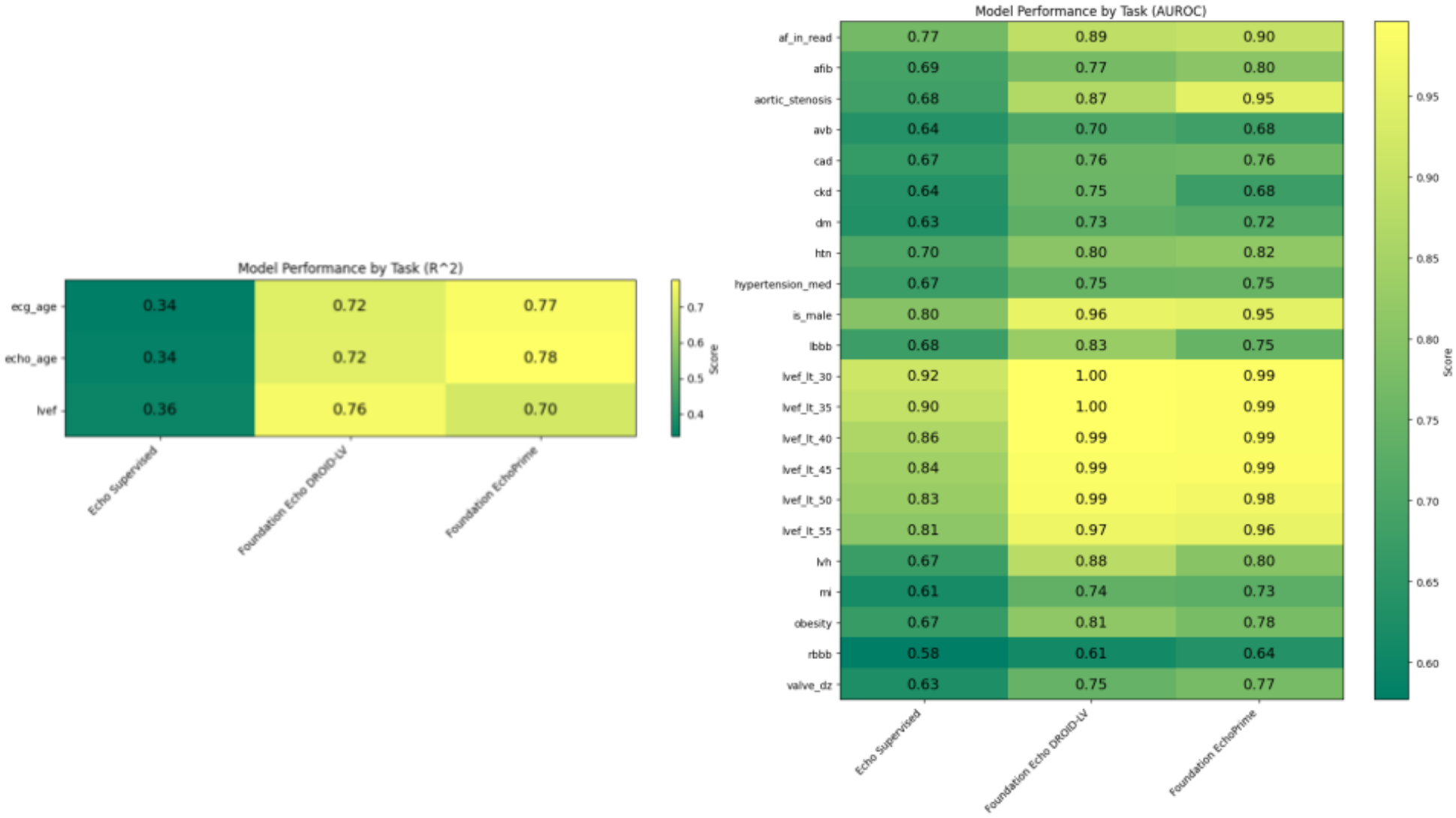
Unimodal Echo foundation comparisons. Performance comparison of internal and external echocardiography foundation models across downstream cardiovascular prediction tasks. The results demonstrate broadly comparable performance across echo encoders and support plug-and-play integration of independently pretrained imaging models within the multimodal framework.

**Supplement Figure 8:**
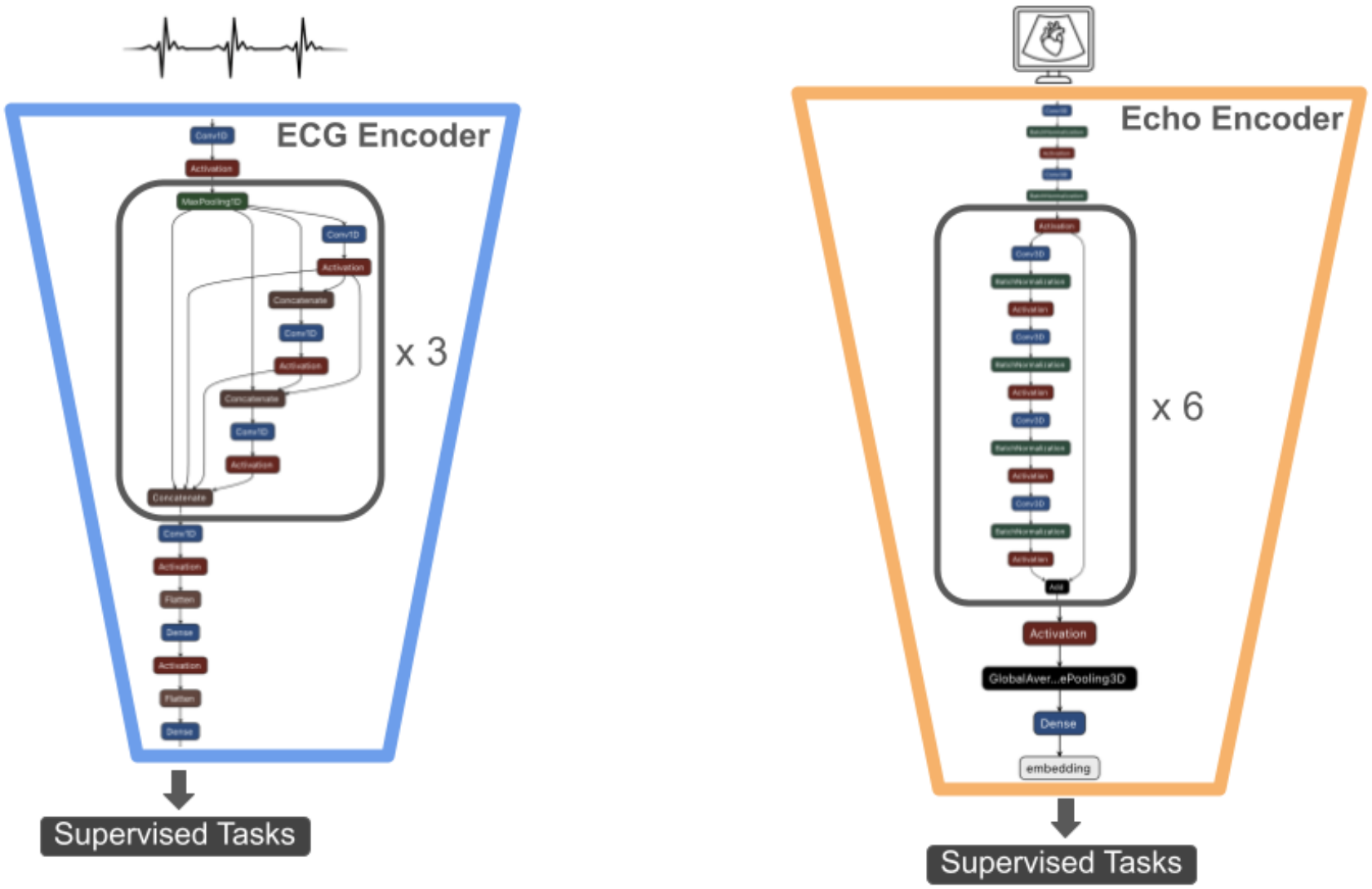
Unimodal encoder architectures. Architectural overview of the ECG and echocardiography encoders used to generate modality-specific latent representations. Each encoder maps raw waveform or video inputs into embeddings that support supervised prediction tasks and downstream multimodal fusion.

**Supplement Figure 9:**
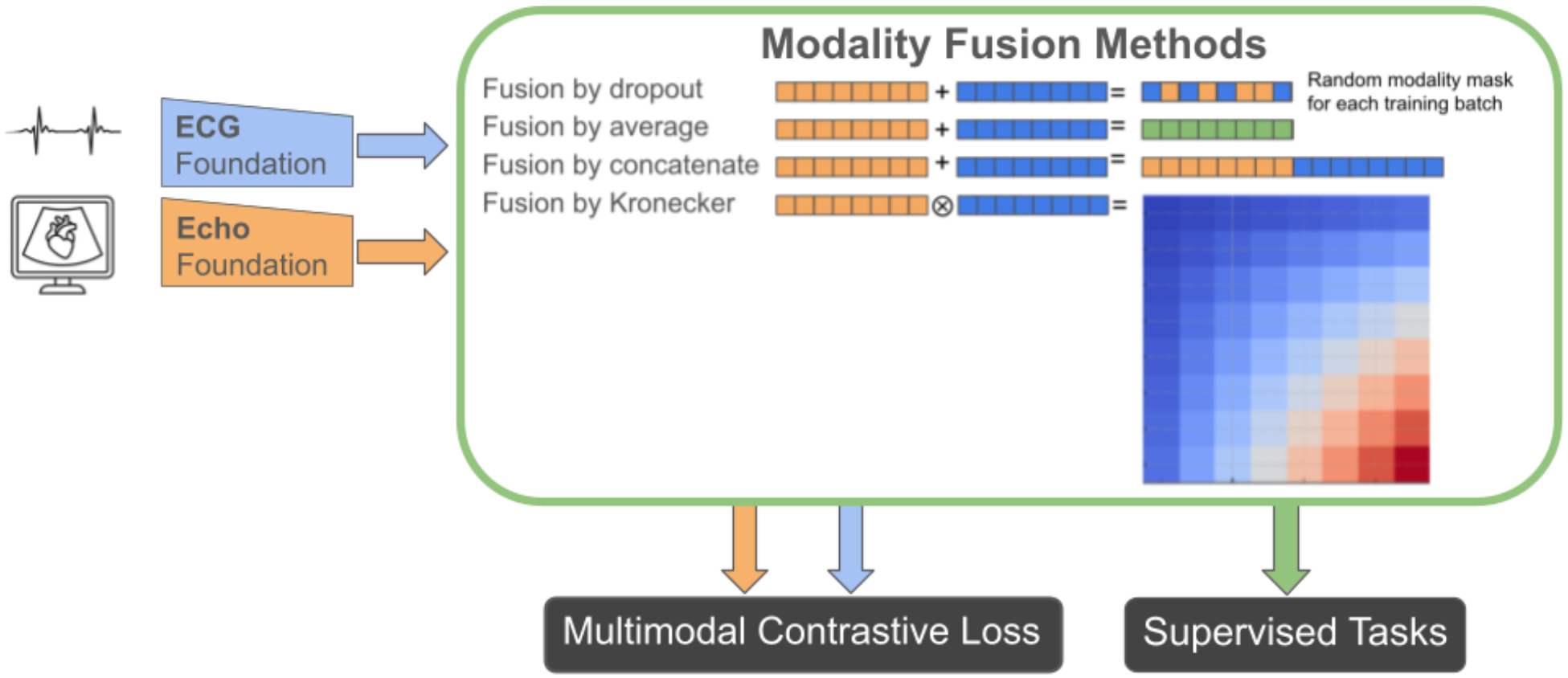
Fusion Method Comparison. Schematic comparison of candidate strategies for combining ECG and echocardiography embeddings, including dropout, averaging, concatenation, and Kronecker-product fusion. Fused representations are used jointly for multimodal contrastive learning and supervised cardiovascular prediction.

**Supplement Figure 10:**
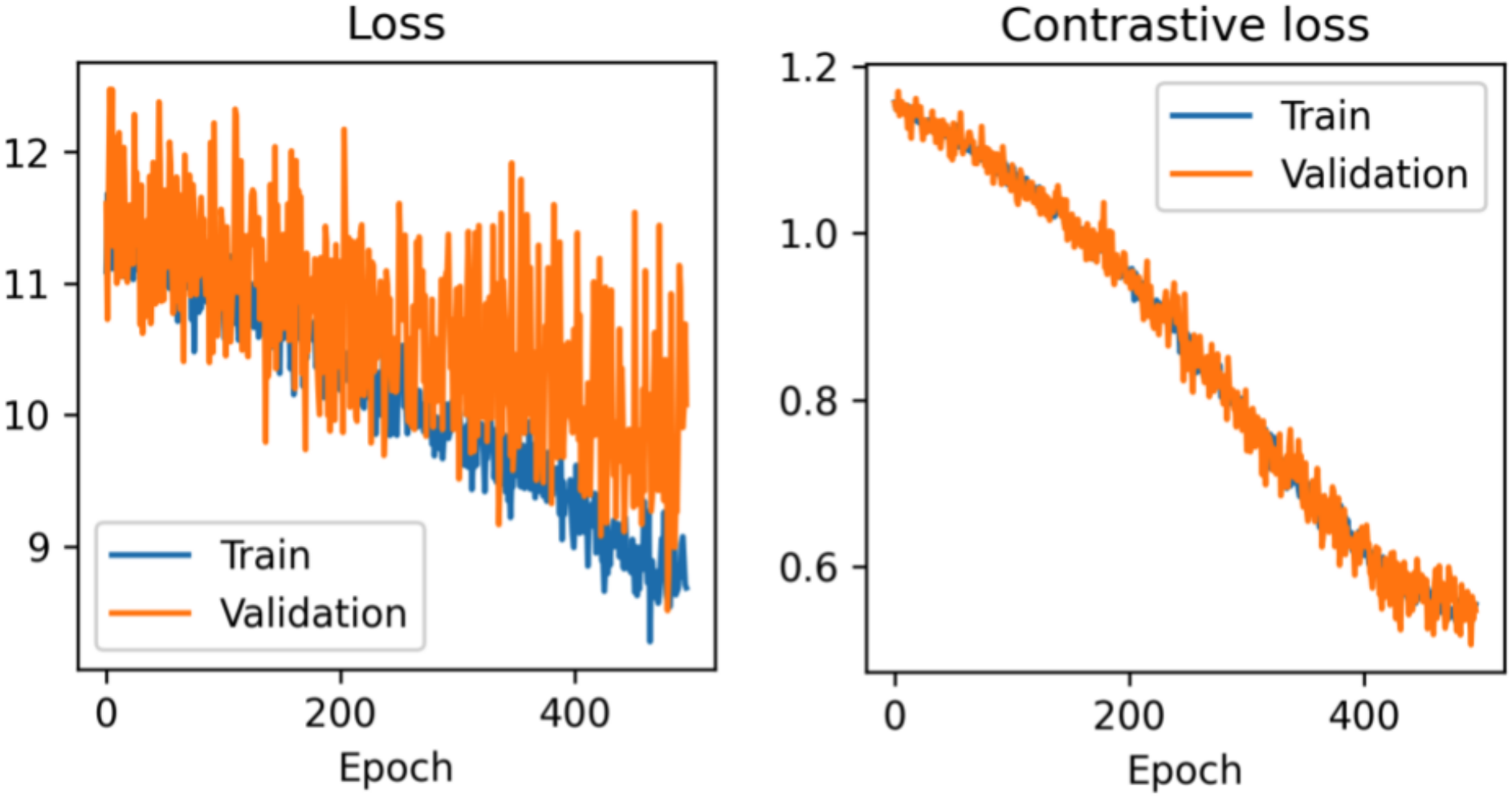
Learning curves during the multimodal training phase. Training and validation trajectories for total supervised loss and contrastive loss during multimodal fine-tuning. Loss curves show progressive optimization of both task prediction and cross-modal representation alignment over training epochs.

**Supplement Figure 11:**
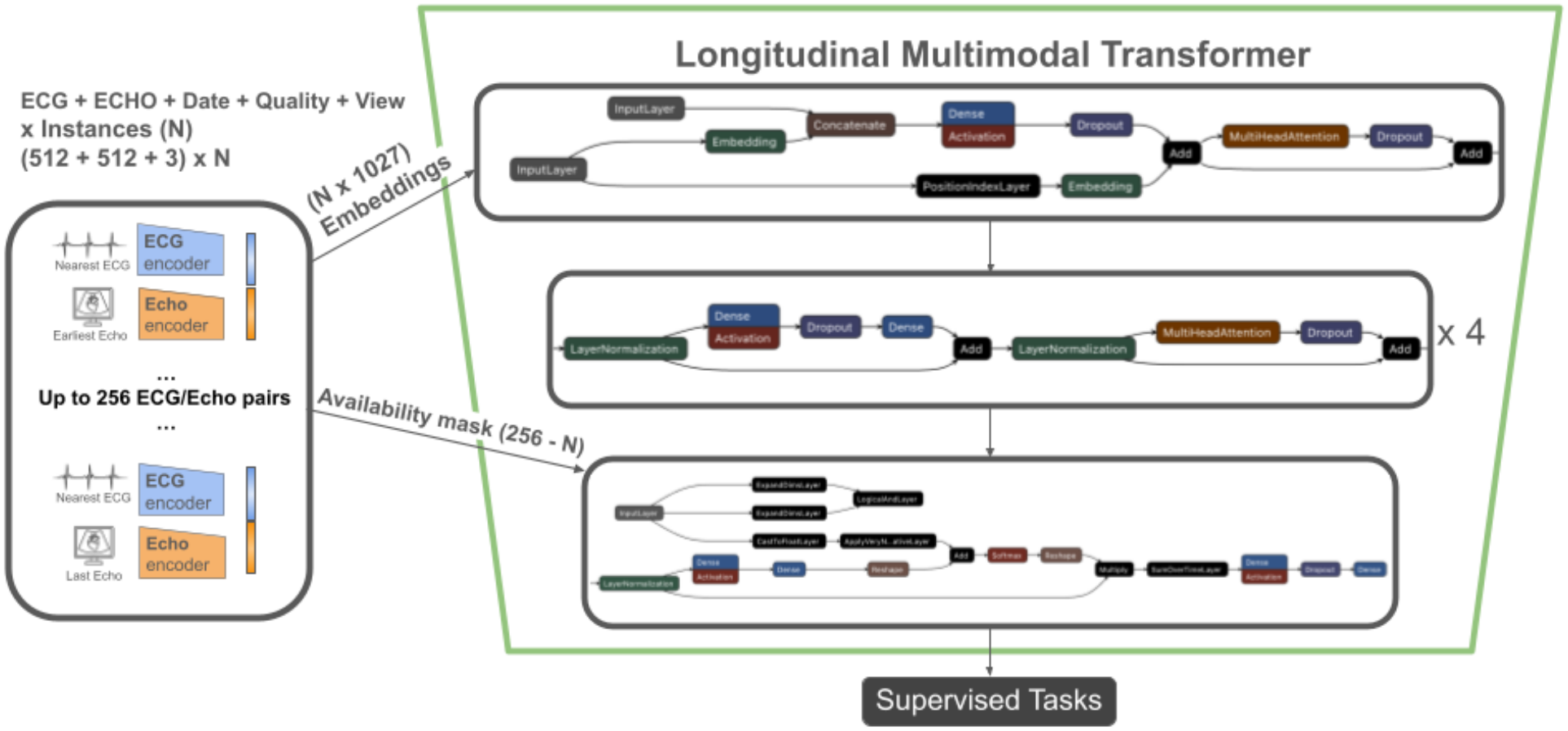
Longitudinal multimodal transformer architecture. Detailed schematic of the transformer used to integrate serial ECG and echocardiography embeddings. The model incorporates modality, date, quality, and view metadata, attends over up to 256 ECG–echo study representations per individual, and outputs supervised predictions for cardiovascular phenotypes.

**Supplement Figure 12:**
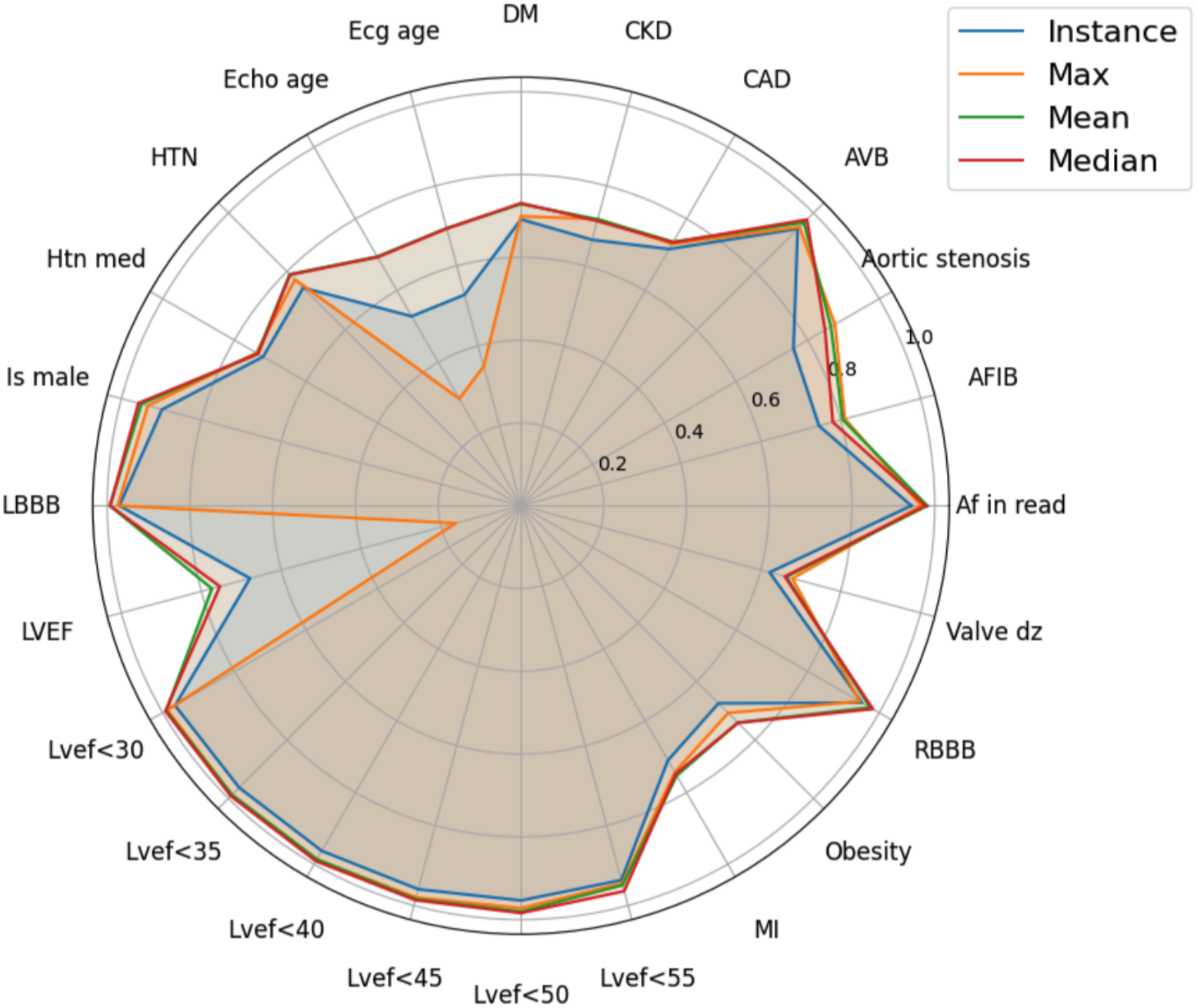
Longitudinal vs instance level prediction. Radar plot comparing single-instance multimodal prediction with longitudinal aggregation strategies using maximum, mean, and median predictions over time. Aggregating information across serial studies improves performance for most tasks relative to single-instance inference, although the magnitude of benefit varies by phenotype.

**Supplement Figure 13:**
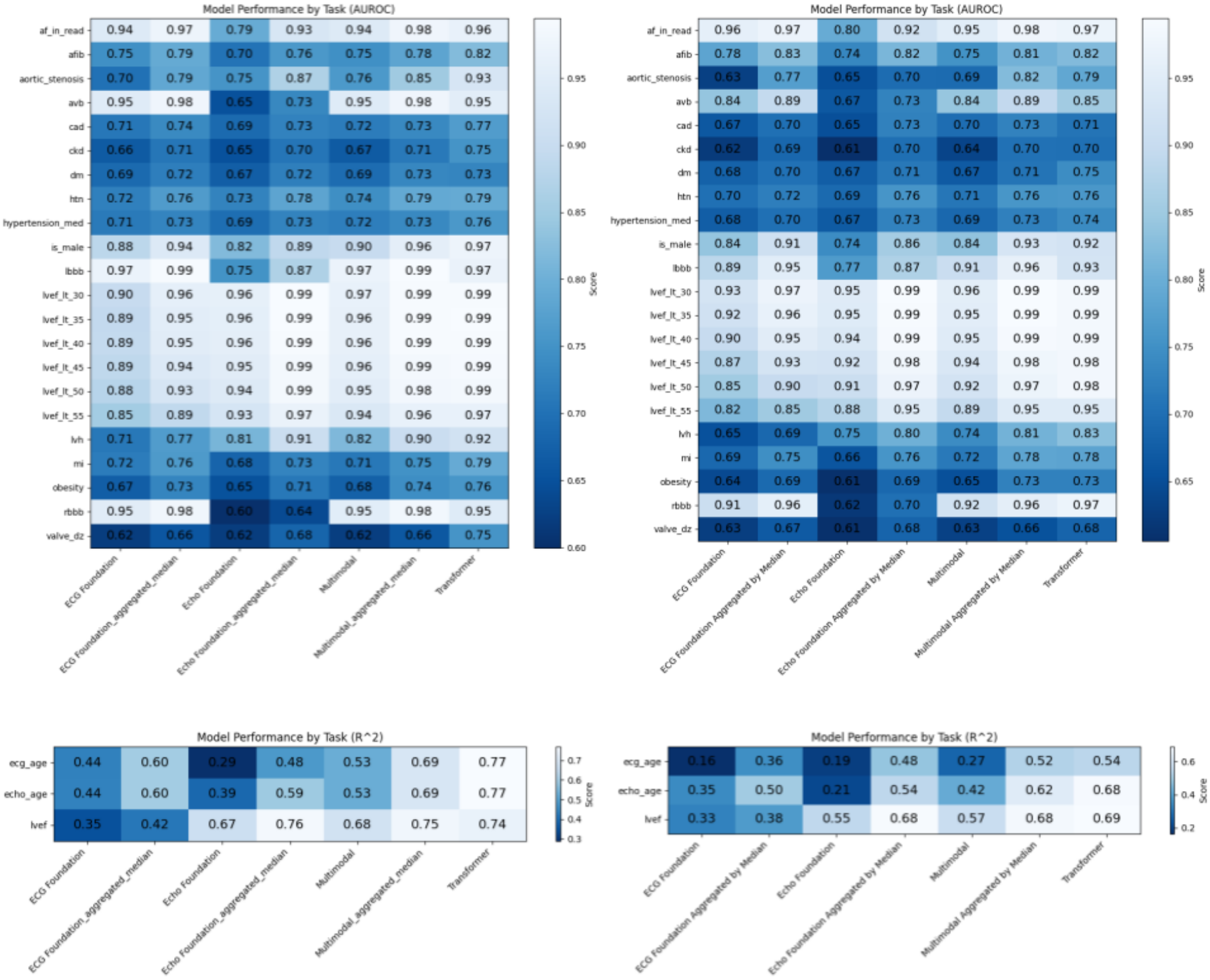
Median Aggregation vs. Transformer Aggregation. Heatmaps comparing simple median aggregation of longitudinal foundation-model outputs with transformer-based longitudinal multimodal integration across classification and regression tasks MGH at left and BWH on the right. The transformer generally outperforms median aggregation, indicating added value from learned temporal attention over serial multimodal representations.

